# The burden of cancer in Africa in 2024 and projected burden to 2050: a country-level analysis of GLOBOCAN estimates for 54 African countries and territories

**DOI:** 10.64898/2026.12.07.26369830

**Authors:** Orsolya Máté, Bashir Ibrahim, Saif-alnasr H. Mohammed, Ahmed A. A. Omer, Simon Klara, Abdelrhman Ahmed Galaleldin Altijani, Hamza Abdullah Mohammed Adam, Bhgah Ibrahim Yusuf Adam, Ahmed Abdelgadir Mohamed Elzaki, Mohammed Elmadani

**Affiliations:** Institute of Emergency Care, Pedagogy of Health and Nursing Sciences, Faculty of Health Sciences, University of Pécs, Pécs, Hungary; Doctoral School of Health Sciences, Faculty of Health Sciences, University of Pécs, Pécs, Hungary; University of Khartoum, Faculty of Public and Environmental Health, Department of Epidemiology, Khartoum, Sudan; Department of Pharmacology and Pharmacotherapy, Albert-Szent-Györgyi Medical School, University of Szeged, 6720 Szeged, Hungary; Department of Pharmacology, Faculty of Pharmacy, Omdurman Islamic University, Omdurman 14415, Sudan; Institute of Clinical Pharmacy, Faculty of Pharmacy, University of Szeged, Szeged, Hungary; Department of Pharmacology, Faculty of Pharmacy, University of Gezira, Wad Madani, Sudan; Department of Public Health, Applied Medical Science Khamis Musaith, King Khalid University, Abha, Saudi Arabia; Jazan University, College of Nursing and Health Sciences, Department of Public Health, Jazan, Saudi Arabia; Department of Public Health, College of Health Sciences, Prince Musaid Bin Abdulrahman University, KSA; Department of Epidemiology, Faculty of Public Health, University of El Imam El Mahdi, Kosti, Sudan

**Author notes:** Corresponding author: **Mohammed Elmadani**, Institute of Emergency Care, Pedagogy of Health and Nursing Sciences, Faculty of Health Sciences, University of Pécs, Hungary, H-7622 Pécs, Vörösmarty Street 4.

**Keywords:** cancer, Africa, GLOBOCAN, incidence, mortality, projections, mortality-to-incidence ratio, cancer control

## Abstract

**Background:** Cancer is an increasing cause of premature death in Africa, but continental estimates rely on earlier GLOBOCAN releases. We used GLOBOCAN 2024 to describe the cancer burden in Africa by country, UN sub-region, sex and cancer site, and to quantify how population growth and ageing alone would change it by 2050.

**Methods:** We analyzed GLOBOCAN 2024 estimates from the Global Cancer Observatory for 54 African countries and territories: new cases, deaths, age-standardized rates (ASR), projections to 2050, 35 cancer sites and deaths by sex. We calculated mortality-to-incidence ratios (MIR), male:female death ratios and projected changes. Projections hold 2024 age-specific rates constant, reflecting demographic change only.

**Results:** In 2024 Africa had 1,215,256 new cancer cases and 726,250 deaths (MIR 0.60). Five countries (Nigeria, Egypt, South Africa, Ethiopia and Algeria) accounted for 44.7% of cases. National incidence ASR ranged from 54.5 to 266.3 and mortality ASR from 36.3 to 181.6 per 100,000. Breast (19.0% of cases), cervical, prostate, colorectal and liver cancers were most frequent. Women accounted for 53.9% of deaths; male predominance was largely confined to Northern Africa. By 2050, annual cases would reach 2.64 million (+118%) and deaths 1.64 million (+125%), with the fastest growth in Eastern and Middle Africa.

**Conclusions:** On demographic trends alone, cancer cases and deaths in Africa would more than double. Absolute burden and age-standardized risk are concentrated in different countries, so planning should consider both. Priorities are stronger registration, prevention, early detection of breast and cervical cancer, and expanded treatment and palliative capacity.

## Background

Cancer is a leading cause of death and premature death worldwide [1]. The latest GLOBOCAN estimates, produced by the International Agency for Research on Cancer (IARC) and the World Health Organization (WHO), put the global burden in 2024 at about 20.6 million new cases and 9.8 million deaths, and project that the number of new cases will reach 34.4 million by 2050, an increase of 67% relative to 2024 [2]. The increase is not evenly distributed: as countries move up the Human Development Index, the profile of cancer shifts and absolute numbers rise with population growth and ageing [3], and recent forecasts from the Global Burden of Disease Study suggest that the rise in cancer deaths to 2050 will be roughly twice as large in low- and middle-income countries as in high-income countries [4]. Africa, with the world’s fastest growing and, on average, youngest population [5], is therefore likely to experience some of the steepest increases in absolute numbers.

The cancer burden in Africa has several characteristics that distinguish it from that in other regions. A larger share of cancers is caused by infections, including human papillomavirus (HPV), hepatitis B and C viruses and HIV-associated malignancies [6, 7]; many patients present with advanced disease [8, 9]; and access to diagnosis, surgery, radiotherapy, systemic therapy and palliative care is limited in many settings [10–12]. Population-based cancer registration covers only a fraction of the continent, so national estimates are frequently extrapolated from a small number of registries or from mortality data and neighboring countries [13, 14]. For sub-Saharan Africa, an estimated 801,392 new cases and 520,158 deaths occurred in 2020, and the burden was expected to almost double by 2040 as a result of population growth and ageing [14]. The Lancet Oncology Commission on cancer in sub-Saharan Africa concluded that, without urgent investment in prevention, registration, universal health coverage and care delivery, the region faces a rapidly growing crisis [15].

Several analyses have described cancer in Africa using GLOBOCAN. Jemal and colleagues summarized the continental burden and opportunities for prevention over a decade ago [16]; Sharma and colleagues characterized 34 cancer types in 54 African countries using GLOBOCAN 2020, estimating about 1.1 million new cases and 711,429 deaths and showing that the mortality-to-incidence ratio (MIR) was inversely related to the Human Development Index [17]; and Ugwu and colleagues recently described incidence, mortality and age-patterned fatality across 36 cancer types using GLOBOCAN 2022 [18]. Broader reviews have highlighted the untold and under-recognized dimensions of cancer on the continent [19, 20]. These analyses are based on earlier releases [21]. The GLOBOCAN 2024 release, with a new base year, an updated list of 34 cancers and 186 countries, and projections to 2050 [2], offers the opportunity to update the picture and to examine, at country level, not only the present burden but also where the projected growth would be concentrated.

We therefore used the GLOBOCAN 2024 estimates for 54 African countries and territories to (i) describe the burden of cancer in 2024 by country, UN sub-region, cancer site and sex; (ii) compare incidence and mortality across countries using both absolute numbers and age-standardized rates, and the mortality-to-incidence ratio as an indicator of relative outcomes; and (iii) quantify the projected change in the number of new cases and deaths to 2050 under constant 2024 age-specific rates, identifying the sub-regions, countries and cancers that would contribute most to the increase.

## Methods

### Study design and data source

This was a descriptive, ecological analysis of secondary aggregated data. We used GLOBOCAN 2024 estimates of cancer incidence and mortality produced by IARC and WHO and made available through the Global Cancer Observatory [22]. GLOBOCAN estimates for each country are derived using the best available source of information — national or regional cancer registry data, mortality statistics, or estimates from neighboring countries — with methods described in detail elsewhere [2, 23]. Because most African countries lack national population-based registration, many estimates rely on data from selected registries or on modelling [13, 14]. Data were extracted from the Global Cancer Observatory as nine export files on [07 September 2026], covering (i) 2024 age-standardized incidence and mortality rates, crude rates, cumulative risk (0–74 years) and numbers of cases and deaths for all cancers combined in 54 African countries and territories, and for Africa by 35 cancer sites; (ii) projected numbers of new cases and deaths for 2025, 2030, 2035, 2040, 2045 and 2050 for all cancers by country, and by cancer site for Africa; and (iii) projected numbers of deaths by sex and country for all cancers combined.

### Countries and sub-regions

The 54 countries and territories were grouped into the five sub-regions of the United Nations geoscheme: Northern Africa (6 countries/territories), Western Africa (16), Eastern Africa (18, including La Réunion, France), Middle Africa (9) and Southern Africa (5). Western Sahara is not represented in the data. Sub-regional groupings were assigned by the authors and country rows summed exactly to the Africa aggregates supplied by GLOBOCAN. In comparisons with sub-Saharan Africa, we approximated this region by Africa excluding UN Northern Africa (which includes Sudan).

### Indicators

For 2024 we extracted the number of new cases and deaths, the crude rate, the age-standardized rate (ASR, per 100,000, world standard population) and the cumulative risk of developing or dying from cancer before age 75. Cancer sites followed the GLOBOCAN classification (35 sites available in the Africa file; percentages by site use the 35-site total, which excludes non-melanoma skin cancer, as denominator). Rates for sex-specific cancers are expressed per 100,000 people of the relevant sex. Projected numbers to 2050 come from the GLOBOCAN projection tool, which applies 2024 age-specific rates to United Nations population projections [5, 24]; in the extracted files the component of change attributed to changing risk was zero for every country and year, so projected changes reflect population growth and population ageing only. Sex was coded 1 = male and 2 = female in the files; we verified this because combinations that are biologically impossible (for example cervical cancer in males) were zero, and male plus female counts equaled the both-sexes total in every country-year. Sex-specific data were available for mortality (all cancers, by country). We derived the following indicators: the mortality-to-incidence ratio (MIR; deaths divided by new cases in the same year), used as a crude indicator of relative outcomes although it is affected by registry completeness, case mix and the stability of incidence [17, 25]; the male:female ratio of deaths; the percentage change in cases and deaths between 2024 and 2050; the compound annual growth rate and the year in which the number would double, by linear interpolation between projection years; each country’s share of the Africa-wide increase in cases and deaths; and the rank of each country by absolute numbers and by ASR. Because an Africa-wide all-cancer ASR was not supplied, we approximated Africa-wide and sub-regional ASRs by the population-weighted mean of national ASRs, with populations back-calculated from cases and crude rates. As a cross-check, summing site-specific ASRs across the 35 sites (with sex-specific sites half-weighted) gave 120.4 (incidence) and 76.2 (mortality) per 100,000, close to the 120.8 and 76.4 obtained by population weighting.

### Statistical analysis

Results are presented descriptively as numbers, rates, ratios and percentages. Associations between country-level indicators were explored with Spearman’s rank correlation coefficient, and differences between sub-regions with the Kruskal–Wallis test. Because the estimates are modelled, the countries are not a random sample and no adjustment for multiple testing was made, p-values are descriptive and should be interpreted as exploratory. Analyses and figures were produced in Python (pandas, SciPy, matplotlib and GeoPandas; country boundaries from Natural Earth) and a spreadsheet of all tables is provided as supplementary material. No individual-level data were used; the data were publicly available and aggregated, so ethical approval and informed consent were not required.

## Results

### Continental burden in 2024

An estimated 1,215,256 new cancer cases and 726,250 cancer deaths occurred in 2024 among about 1.51 billion people, corresponding to crude rates of 80.3 and 48.0 per 100,000 and approximate age-standardized rates of 120.8 and 76.4 per 100,000 (Table 1). The MIR was 0.60: about six deaths for every ten new cases. On a population-weighted basis, the cumulative risk of developing and of dying from cancer before age 75 averaged about 12.8% and 8.5%. Women accounted for 53.9% of cancer deaths (391,507 versus 334,743 in men; male:female ratio 0.86).

**Table 1.** Cancer burden in Africa, 2024, and projected burden in 2030, 2040 and 2050 (54 countries/territories; all cancers).

| **Indicator** | **2024** | **2030** | **2040** | **2050** | **Change 2024–2050** |
|---|---|---|---|---|---|
| New cancer cases | 1,215,256 | 1,469,458 | 1,991,889 | 2,643,954 | +117.6% |
| Cancer deaths | 726,250 | 884,599 | 1,215,361 | 1,635,503 | +125.2% |
| Male deaths | 334,743 | 409,254 | 565,971 | 766,996 | +129.1% |
| Female deaths | 391,507 | 475,344 | 649,380 | 868,505 | +121.8% |
| MIR (deaths ÷ cases) | 0.60 | 0.60 | 0.61 | 0.62 |  |
| Male:female deaths | 0.86 | 0.86 | 0.87 | 0.88 |  |

Rates for 2024: crude 80.3 (incidence) and 48.0 (mortality) per 100,000; approximate ASR 120.8 and 76.4 (population-weighted mean of national ASRs). Projections hold 2024 age-specific rates constant. MIR, mortality-to-incidence ratio.

### Sub-regional patterns

Eastern and Northern Africa together contributed just over half of all cases (27.5% and 26.6%) and deaths (28.1% and 25.3%), followed by Western Africa (25.0% of cases; 26.0% of deaths), Middle Africa (11.6%; 12.1%) and Southern Africa (9.2%; 8.5%) (Table 2). Shares of cases departed from population shares: Northern Africa held 17.9% of the population but 26.6% of cases, and Southern Africa 4.8% of the population but 9.2% of cases, whereas Eastern Africa held 33.0% of the population and 27.5% of cases. Approximate ASRs were highest in Southern Africa (incidence 161.7; mortality 89.4 per 100,000) and lowest in Eastern Africa (113.4; 73.9), with Northern Africa second highest (133.9; 78.5) (Figures 2 and 3). The MIR was lowest in Southern (0.55) and Northern Africa (0.57) and highest in Western and Middle Africa (0.62 and 0.62). Across countries, the median MIR differed by sub-region (p < 0.001), whereas differences in national incidence and mortality ASRs were borderline (p = 0.054 and p = 0.077).

**Table 2.**
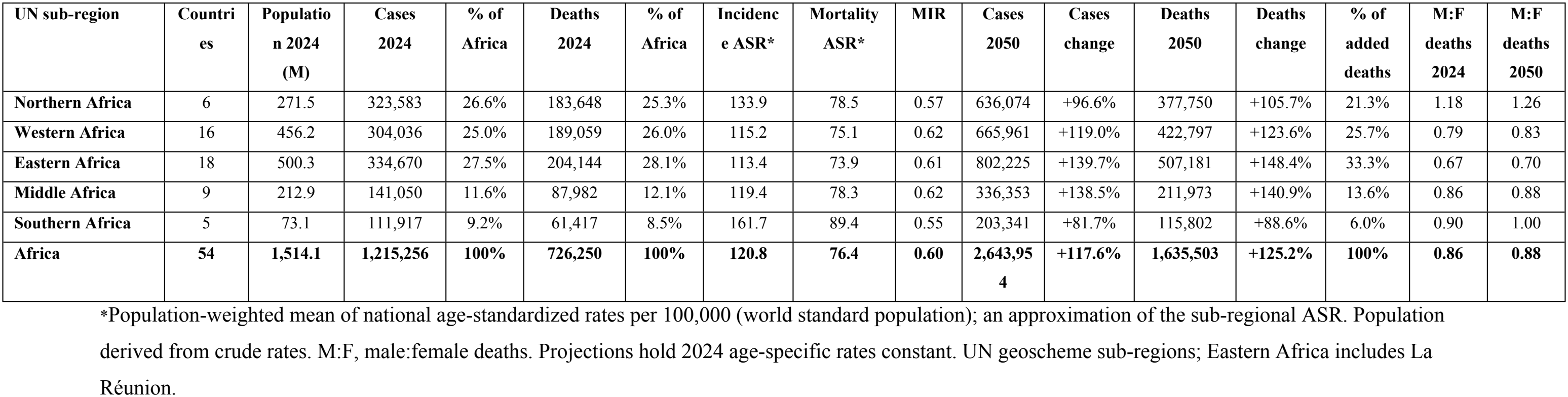
Cancer burden by UN sub-region in Africa: 2024 estimates and projections to 2050 (all cancers, both sexes).

**Figure 1.**
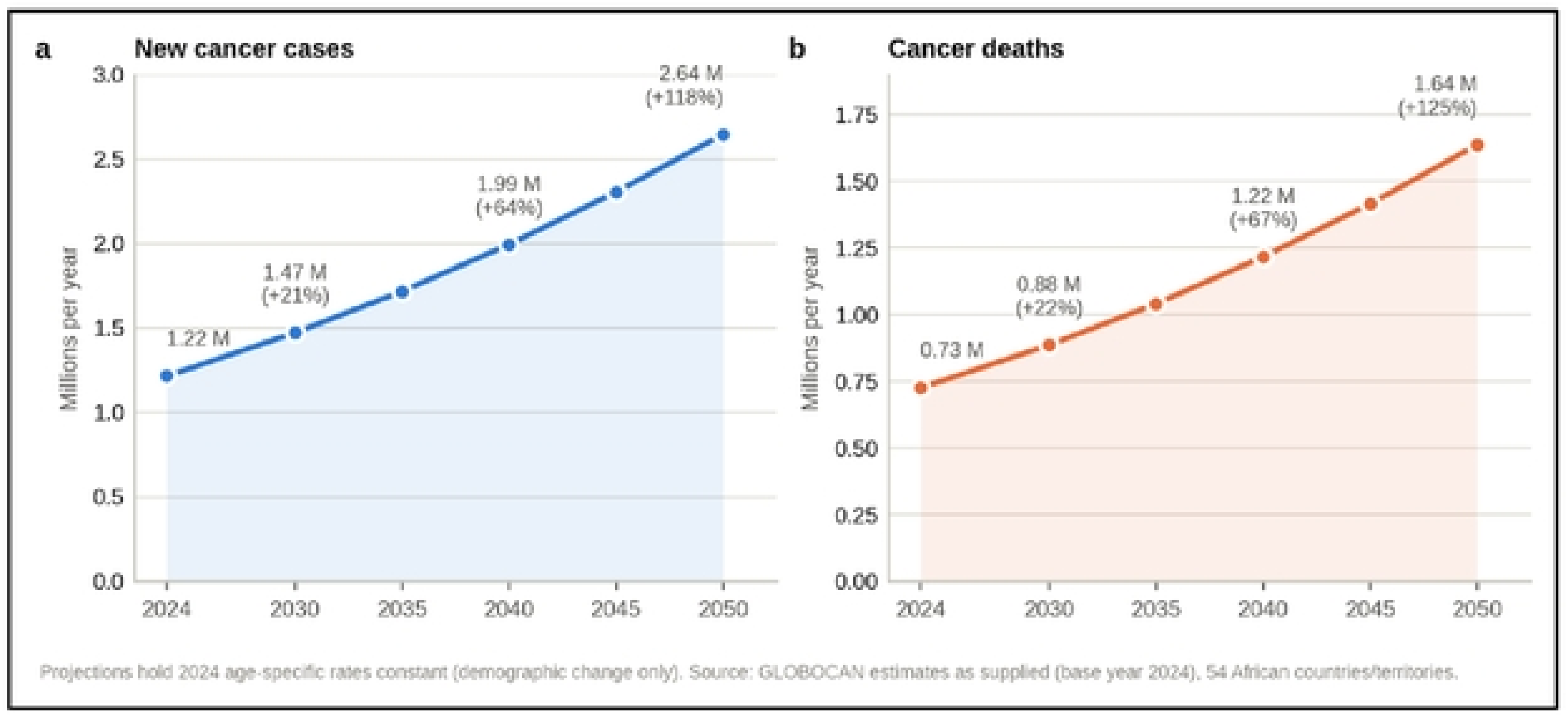
Projected annual new cancer cases (a) and cancer deaths (b) in Africa, 2024-2050 (54 countries/territories; all cancers, both sexes). Labels show millions per year and the percentage change relative to 2024. Projections hold 2024 age-specific rates constant, so they reflect population growth and ageing only.

**Figure 2.**
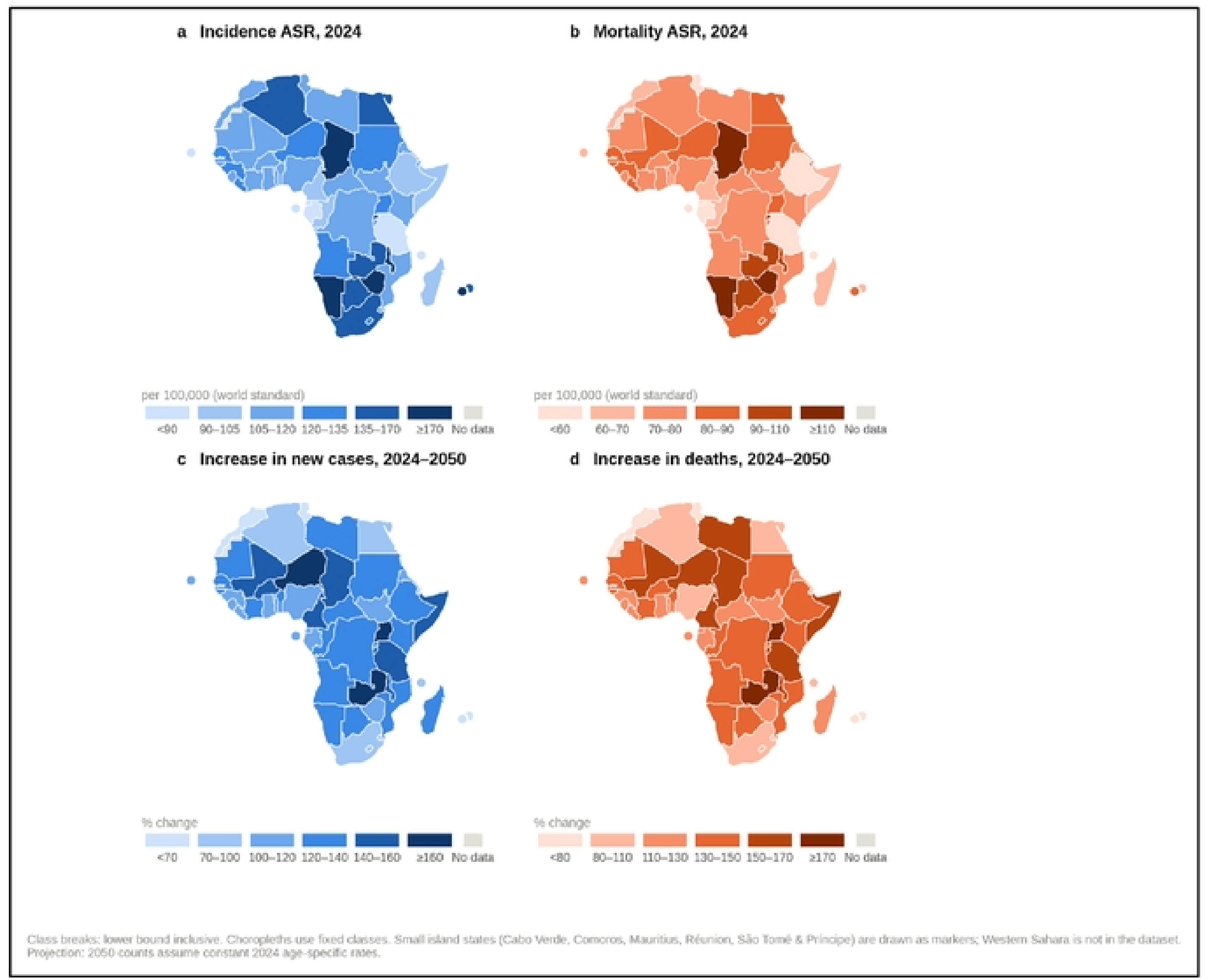
Age-standardized incidence (a) and mortality (b) rates per 100,000 in 2024, and projected percentage increase in new cases (c) and deaths (d) between 2024 and 2050, by country (all cancers, both sexes). Blue = incidence measures; orange = mortality measures. Small island states are shown as markers; Western Sahara is not in the dataset.

### Incidence and mortality across countries

The absolute burden was concentrated in a few large countries (Table 3; Supplementary Figure S1). Nigeria, Egypt, South Africa, Ethiopia and Algeria had the most cases (152,261, 137,390, 101,598, 79,239, 72,825, respectively) and together accounted for 44.7% of all cases; the ten countries with the most cases accounted for 63.2% of cases, and the ten with the most deaths for 61.8% of deaths (43.8% for the top five). Age-standardized rates told a different story (Figure 3). Incidence ASR ranged almost five-fold, from 54.5 per 100,000 in São Tomé and Príncipe to 266.3 in Zimbabwe (median 116.9; interquartile range 108.3–131.2), and mortality ASR from 36.3 to 181.6 (median 76.2; 69.3–83.6). After Zimbabwe, the highest incidence ASRs were in Réunion (218.9), Namibia (202.2), Chad (179.9) and Malawi (171.1), and the highest mortality ASRs in Namibia (126.9), Chad (121.5), Malawi (109.5) and Zambia (96.8); Zimbabwe’s incidence ASR was 2.3 times the national median and merits cautious interpretation. The lowest rates were in São Tomé and Príncipe, Tanzania (77.9; 52.8) and Gabon (83.5; 55.3). Incidence and mortality ASRs were closely correlated across countries (Spearman ρ = 0.88).

**Table 3.** Cancer incidence and mortality by country, 2024 (all cancers, both sexes), ordered by number of new cases.

|  |  |  | **Incidence** |  |  |  | **Mortality** |  |  |  |  |
| **Country** | **Sub-region** | **Population (M)** | **Cases** | **ASR** | **Cum. risk (%)** | **ASR rank** | **Deaths** | **ASR** | **Cum. risk (%)** | **ASR rank** | **MIR** |
|---|---|---|---|---|---|---|---|---|---|---|---|
| Nigeria | Western | 232.7 | 152,261 | 113.7 | 12.1 | 32 | 90,795 | 71.3 | 8.0 | 40 | 0.60 |
| Egypt | Northern | 116.5 | 137,390 | 137.6 | 14.6 | 11 | 80,512 | 82.3 | 9.3 | 16 | 0.59 |
| South Africa | Southern | 64.0 | 101,598 | 161.5 | 17.3 | 7 | 55,356 | 87.9 | 9.6 | 11 | 0.54 |
| Ethiopia | Eastern | 132.1 | 79,239 | 94.6 | 9.9 | 47 | 46,841 | 59.4 | 6.6 | 48 | 0.59 |
| Algeria | Northern | 46.8 | 72,825 | 153.3 | 16.0 | 8 | 37,135 | 79.4 | 9.0 | 22 | 0.51 |
| DR Congo | Middle | 109.3 | 69,739 | 116.3 | 12.6 | 29 | 44,261 | 77.0 | 8.7 | 25 | 0.63 |
| Morocco | Northern | 38.1 | 47,944 | 112.9 | 12.0 | 37 | 26,459 | 62.2 | 7.1 | 45 | 0.55 |
| Sudan | Northern | 50.5 | 41,022 | 132.5 | 14.3 | 14 | 25,766 | 87.2 | 9.9 | 12 | 0.63 |
| Kenya | Eastern | 56.4 | 35,867 | 111.0 | 12.3 | 39 | 22,888 | 74.6 | 8.7 | 33 | 0.64 |
| Uganda | Eastern | 50.0 | 29,966 | 123.9 | 13.3 | 16 | 18,205 | 81.4 | 9.2 | 19 | 0.61 |
| Tanzania | Eastern | 68.6 | 29,044 | 77.9 | 8.7 | 53 | 18,661 | 52.8 | 6.1 | 53 | 0.64 |
| Angola | Middle | 37.9 | 27,511 | 120.8 | 12.4 | 19 | 16,190 | 76.3 | 8.3 | 27 | 0.59 |
| Ghana | Western | 34.4 | 27,260 | 113.6 | 12.2 | 33 | 17,662 | 75.8 | 8.4 | 30 | 0.65 |
| Zimbabwe | Eastern | 16.6 | 25,125 | 266.3 | 25.1 | 1 | 16,378 | 181.6 | 18.2 | 1 | 0.65 |
| Mozambique | Eastern | 34.6 | 25,058 | 119.1 | 11.8 | 22 | 14,645 | 75.2 | 8.0 | 32 | 0.58 |
| Malawi | Eastern | 21.7 | 23,246 | 171.1 | 17.0 | 5 | 13,676 | 109.5 | 11.8 | 4 | 0.59 |
| Madagascar | Eastern | 32.0 | 21,354 | 99.5 | 10.3 | 46 | 13,019 | 64.4 | 7.1 | 43 | 0.61 |
| Côte d'Ivoire | Western | 31.9 | 20,402 | 114.0 | 12.0 | 31 | 12,710 | 75.2 | 8.3 | 31 | 0.62 |
| Chad | Middle | 20.3 | 18,655 | 179.9 | 18.7 | 4 | 12,047 | 121.5 | 13.3 | 3 | 0.65 |
| Zambia | Eastern | 21.3 | 16,582 | 151.8 | 15.9 | 9 | 9,792 | 96.8 | 10.7 | 5 | 0.59 |
| Tunisia | Northern | 12.3 | 16,332 | 105.7 | 11.3 | 43 | 9,059 | 58.0 | 6.6 | 49 | 0.55 |
| Niger | Western | 27.0 | 16,234 | 121.2 | 13.2 | 17 | 10,426 | 82.3 | 9.3 | 17 | 0.64 |
| Cameroon | Middle | 29.1 | 16,087 | 99.7 | 10.9 | 45 | 9,719 | 63.5 | 7.2 | 44 | 0.60 |
| Senegal | Western | 18.5 | 14,358 | 121.1 | 12.5 | 18 | 9,659 | 84.9 | 9.2 | 13 | 0.67 |
| Mali | Western | 24.5 | 13,942 | 116.5 | 11.8 | 28 | 9,026 | 80.2 | 8.4 | 20 | 0.65 |
| Burkina Faso | Western | 23.6 | 13,631 | 109.5 | 11.9 | 40 | 8,994 | 76.0 | 8.6 | 29 | 0.66 |
| Rwanda | Eastern | 14.3 | 12,440 | 136.0 | 14.6 | 12 | 7,991 | 90.9 | 10.2 | 7 | 0.64 |
| Guinea | Western | 14.8 | 11,592 | 127.4 | 13.4 | 15 | 7,746 | 88.4 | 9.7 | 9 | 0.67 |
| Somalia | Eastern | 19.0 | 9,983 | 103.6 | 11.2 | 44 | 6,155 | 68.6 | 7.8 | 41 | 0.62 |
| Benin | Western | 14.5 | 9,193 | 113.3 | 12.8 | 34 | 5,818 | 74.0 | 8.7 | 34 | 0.63 |
| South Sudan | Eastern | 11.9 | 8,124 | 107.9 | 11.8 | 41 | 5,218 | 72.7 | 8.3 | 36 | 0.64 |
| Libya | Northern | 7.4 | 8,070 | 118.9 | 12.5 | 23 | 4,717 | 71.3 | 7.9 | 39 | 0.58 |
| Burundi | Eastern | 14.0 | 7,992 | 113.2 | 12.2 | 35 | 4,993 | 76.1 | 8.6 | 28 | 0.62 |
| Togo | Western | 9.5 | 7,031 | 117.7 | 12.3 | 26 | 4,351 | 77.1 | 8.4 | 24 | 0.62 |
| Sierra Leone | Western | 8.6 | 6,357 | 118.3 | 12.5 | 24 | 4,071 | 79.5 | 8.8 | 21 | 0.64 |
| Liberia | Western | 5.6 | 4,217 | 120.3 | 12.4 | 20 | 2,745 | 82.1 | 8.8 | 18 | 0.65 |
| Namibia | Southern | 3.0 | 4,205 | 202.2 | 19.3 | 3 | 2,520 | 126.9 | 13.0 | 2 | 0.60 |
| Mauritania | Western | 5.2 | 3,605 | 119.2 | 12.6 | 21 | 2,281 | 78.9 | 8.7 | 23 | 0.63 |
| Congo | Middle | 6.3 | 3,575 | 94.1 | 11.0 | 48 | 2,264 | 61.4 | 7.3 | 46 | 0.63 |
| Réunion | Eastern | 0.9 | 3,337 | 218.9 | 22.5 | 2 | 1,462 | 83.6 | 9.0 | 14 | 0.44 |
| Mauritius | Eastern | 1.3 | 2,976 | 147.6 | 15.3 | 10 | 1,471 | 67.7 | 7.3 | 42 | 0.49 |
| Botswana | Southern | 2.5 | 2,900 | 165.0 | 16.9 | 6 | 1,558 | 92.0 | 10.1 | 6 | 0.54 |
| Eritrea | Eastern | 3.5 | 2,689 | 111.5 | 11.9 | 38 | 1,703 | 73.2 | 8.3 | 35 | 0.63 |
| Central African Rep. | Middle | 5.3 | 2,635 | 113.1 | 12.6 | 36 | 1,698 | 76.8 | 9.0 | 26 | 0.64 |
| Lesotho | Southern | 2.3 | 2,136 | 134.9 | 13.8 | 13 | 1,341 | 89.2 | 9.6 | 8 | 0.63 |
| Gambia | Western | 2.8 | 1,921 | 117.9 | 12.4 | 25 | 1,387 | 88.0 | 9.6 | 10 | 0.72 |
| Guinea-Bissau | Western | 2.2 | 1,584 | 117.2 | 12.3 | 27 | 1,070 | 83.5 | 9.1 | 15 | 0.68 |
| Gabon | Middle | 2.5 | 1,573 | 83.5 | 9.2 | 52 | 994 | 55.3 | 6.4 | 52 | 0.63 |
| Eq. Guinea | Middle | 1.9 | 1,191 | 84.9 | 9.2 | 51 | 755 | 56.6 | 6.4 | 50 | 0.63 |
| Eswatini | Southern | 1.2 | 1,078 | 114.3 | 10.9 | 30 | 642 | 71.8 | 7.1 | 38 | 0.60 |
| Djibouti | Eastern | 1.2 | 1,072 | 106.8 | 11.9 | 42 | 697 | 71.8 | 8.5 | 37 | 0.65 |
| Comoros | Eastern | 0.9 | 576 | 87.2 | 9.3 | 49 | 349 | 55.7 | 6.4 | 51 | 0.61 |
| Cabo Verde | Western | 0.5 | 448 | 85.5 | 9.8 | 50 | 318 | 61.4 | 7.3 | 47 | 0.71 |
| São Tomé & Príncipe | Middle | 0.2 | 84 | 54.5 | 6.5 | 54 | 54 | 36.3 | 4.4 | 54 | 0.64 |

ASR, age-standardized rate per 100,000 (world standard population); Cum. risk, cumulative risk 0–74 years (%); ASR rank, rank among 54 (1 = highest); MIR, mortality-to-incidence ratio. Population derived from crude rates (rounded), so small countries carry rounding error.

**Figure 3.**
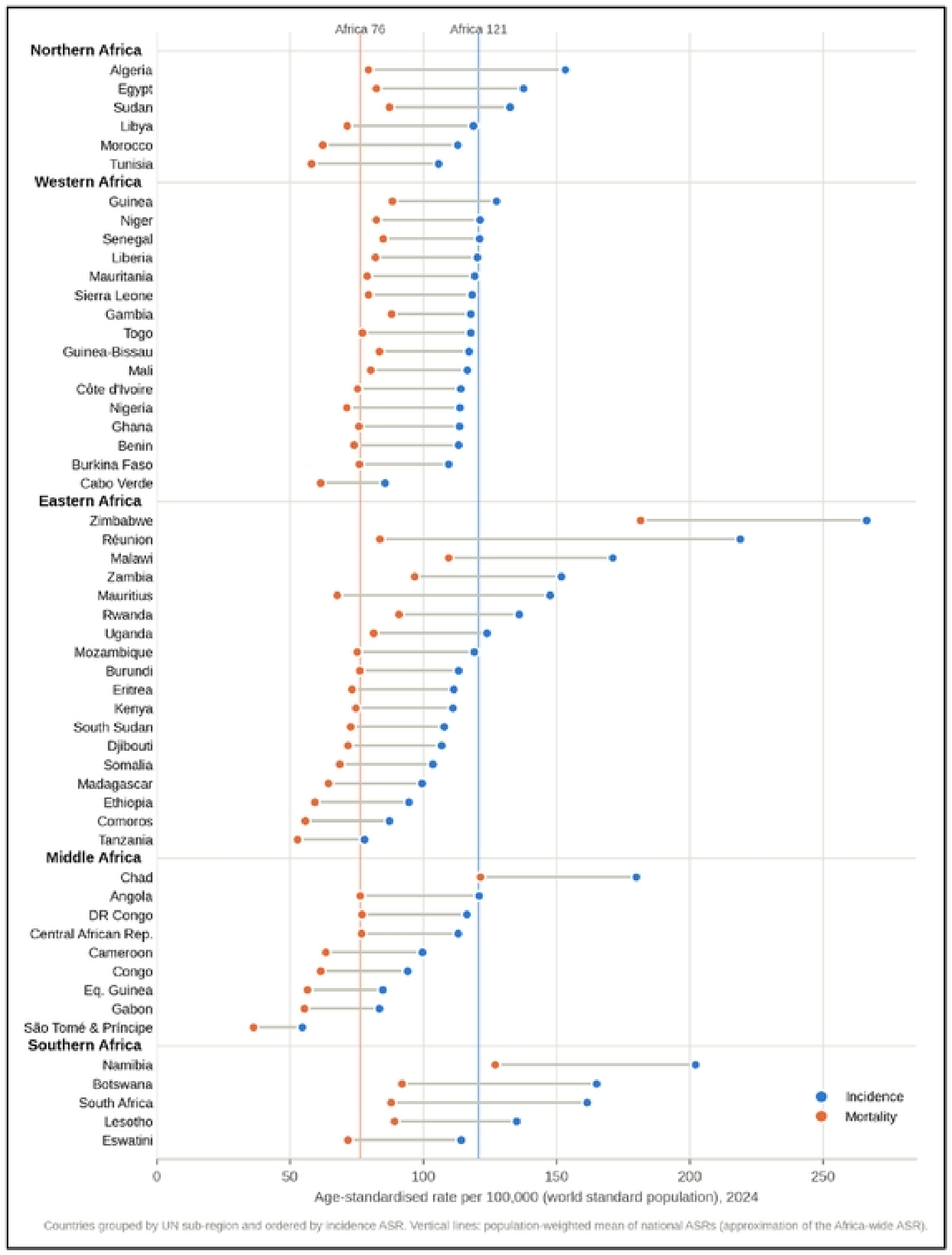
Age-standardized incidence (blue) and mortality (orange) rates per 100,000 by country, 2024 (all cancers, both sexes), grouped by UN sub-region and ordered by incidence ASR within each group. Vertical lines show the population-weighted means of national ASRs.

Ranking by count and by rate diverged markedly (Figure 8; Table 7). Nigeria ranked first for deaths but 40th for mortality ASR, Ethiopia fourth and 48th, and Tanzania tenth and 53rd; conversely Namibia (37th by deaths; 2nd by ASR), Botswana (42nd; 6th) and Lesotho (46th; 8th) had few deaths in absolute terms but high age-standardized mortality. Population size therefore drives absolute ranking, while the rate ranking is more relevant to comparing risk between populations.

### Mortality-to-incidence ratio

National MIR ranged from 0.44 (Réunion) to 0.72 (The Gambia) with a median of 0.63 (interquartile range 0.59–0.64) (Supplementary Figure S2). The lowest ratios were in Réunion, Mauritius, Algeria and Botswana (0.44, 0.49, 0.51, 0.54) and the highest in The Gambia, Cabo Verde, Guinea-Bissau, Senegal and Guinea (0.72, 0.71, 0.68, 0.67, 0.67). Median MIR was 0.65 in Western, 0.63 in Middle, 0.61 in Eastern, 0.60 in Southern and 0.57 in Northern Africa. MIR was only weakly and not significantly related to incidence ASR (ρ = -0.25, p = 0.066). Because MIR depends on registry completeness and case mix as well as on survival, it is best read as a crude indicator of relative outcomes rather than a direct measure of health-system performance.

### Cancer sites

Breast cancer was the most common cancer in Africa (225,435 cases; 19.0% of the 35-site total), followed by cervical (124,546; 10.5%), prostate (111,450; 9.4%), colorectal (77,383; 6.5%) and liver cancer (69,217; 5.8%) (Table 5; Figure 5). The ranking by deaths was different: breast (99,987; 13.9% of deaths), cervical (73,354; 10.2%), liver (62,085; 8.6%) and prostate cancer (61,755; 8.6%) led, followed by unspecified sites (50,509), lung (40,985) and colorectal cancer (40,580). Site-specific MIR ranged from 0.16 (thyroid) to 0.96 (pancreas), with high ratios also for mesothelioma (0.92), liver (0.90), oesophagus (0.90), brain and central nervous system (0.88) and lung (0.87), and low ratios for thyroid, testis (0.25), Hodgkin lymphoma (0.26), melanoma (0.34), Kaposi sarcoma (0.40) and breast cancer (0.44) (Supplementary Figure S2). “Unspecified sites” recorded more deaths than cases (MIR 1.32), which reflects coding rather than biology. Rates for breast, cervical, corpus uteri, ovarian, vaginal and vulval cancers are expressed per 100,000 women, and for prostate, penile and testicular cancer per 100,000 men.

**Table 4.** Projected new cancer cases and cancer deaths by country, 2024–2050 (all cancers, both sexes; constant 2024 age-specific rates).

|  | **New cancer cases** |  |  |  |  | **Cancer deaths** |  |  |  |  |  |
| **Country** | **2024** | **2030** | **2040** | **2050** | **Change** | **2024** | **2030** | **2040** | **2050** | **Change** | **% of added deaths** |
|---|---|---|---|---|---|---|---|---|---|---|---|
| Nigeria | 152,261 | 179,737 | 238,528 | 312,744 | +105.4% | 90,795 | 107,683 | 143,600 | 189,031 | +108.2% | 10.8% |
| Egypt | 137,390 | 164,230 | 215,110 | 271,856 | +97.9% | 80,512 | 97,118 | 129,069 | 164,917 | +104.8% | 9.3% |
| South Africa | 101,598 | 118,902 | 149,322 | 181,107 | +78.3% | 55,356 | 65,441 | 83,268 | 102,200 | +84.6% | 5.2% |
| Ethiopia | 79,239 | 97,302 | 135,193 | 185,437 | +134.0% | 46,841 | 57,811 | 81,167 | 113,347 | +142.0% | 7.3% |
| Algeria | 72,825 | 88,081 | 115,787 | 142,390 | +95.5% | 37,135 | 45,839 | 62,096 | 77,260 | +108.1% | 4.4% |
| DR Congo | 69,739 | 84,691 | 117,363 | 164,393 | +135.7% | 44,261 | 53,652 | 74,308 | 104,488 | +136.1% | 6.6% |
| Morocco | 47,944 | 55,745 | 68,435 | 80,118 | +67.1% | 26,459 | 31,169 | 39,021 | 46,334 | +75.1% | 2.2% |
| Sudan | 41,022 | 50,781 | 70,123 | 95,705 | +133.3% | 25,766 | 32,001 | 44,563 | 61,867 | +140.1% | 4.0% |
| Kenya | 35,867 | 44,098 | 61,996 | 84,438 | +135.4% | 22,888 | 28,324 | 40,349 | 55,718 | +143.4% | 3.6% |
| Uganda | 29,966 | 38,544 | 58,029 | 85,556 | +185.5% | 18,205 | 23,506 | 35,942 | 54,455 | +199.1% | 4.0% |
| Tanzania | 29,044 | 35,902 | 51,873 | 74,195 | +155.5% | 18,661 | 23,164 | 33,803 | 48,941 | +162.3% | 3.3% |
| Angola | 27,511 | 33,682 | 46,824 | 64,275 | +133.6% | 16,190 | 19,911 | 27,885 | 38,529 | +138.0% | 2.5% |
| Ghana | 27,260 | 33,240 | 45,215 | 58,876 | +116.0% | 17,662 | 21,705 | 29,909 | 39,261 | +122.3% | 2.4% |
| Zimbabwe | 25,125 | 28,942 | 37,930 | 51,733 | +105.9% | 16,378 | 18,949 | 25,030 | 34,415 | +110.1% | 2.0% |
| Mozambique | 25,058 | 30,562 | 42,991 | 59,282 | +136.6% | 14,645 | 17,835 | 25,309 | 35,428 | +141.9% | 2.3% |
| Malawi | 23,246 | 29,285 | 42,208 | 58,211 | +150.4% | 13,676 | 17,331 | 25,531 | 36,036 | +163.5% | 2.5% |
| Madagascar | 21,354 | 26,080 | 35,498 | 47,021 | +120.2% | 13,019 | 16,000 | 22,014 | 29,617 | +127.5% | 1.8% |
| Côte d'Ivoire | 20,402 | 25,229 | 35,576 | 48,162 | +136.1% | 12,710 | 15,867 | 22,699 | 30,860 | +142.8% | 2.0% |
| Chad | 18,655 | 23,272 | 33,542 | 47,032 | +152.1% | 12,047 | 15,051 | 21,740 | 30,742 | +155.2% | 2.1% |
| Zambia | 16,582 | 21,707 | 32,988 | 47,480 | +186.3% | 9,792 | 12,984 | 20,149 | 29,464 | +200.9% | 2.2% |
| Tunisia | 16,332 | 19,067 | 23,413 | 27,080 | +65.8% | 9,059 | 10,699 | 13,354 | 15,577 | +72.0% | 0.7% |
| Niger | 16,234 | 20,278 | 29,335 | 42,464 | +161.6% | 10,426 | 13,017 | 18,803 | 27,329 | +162.1% | 1.9% |
| Cameroon | 16,087 | 19,977 | 28,712 | 40,291 | +150.5% | 9,719 | 12,139 | 17,674 | 25,074 | +158.0% | 1.7% |
| Senegal | 14,358 | 17,592 | 24,769 | 34,330 | +139.1% | 9,659 | 11,851 | 16,857 | 23,777 | +146.2% | 1.6% |
| Mali | 13,942 | 17,146 | 24,465 | 34,575 | +148.0% | 9,026 | 11,140 | 16,030 | 22,786 | +152.4% | 1.5% |
| Burkina Faso | 13,631 | 16,735 | 23,732 | 33,096 | +142.8% | 8,994 | 11,091 | 15,910 | 22,404 | +149.1% | 1.5% |
| Rwanda | 12,440 | 15,009 | 20,573 | 28,502 | +129.1% | 7,991 | 9,673 | 13,441 | 18,840 | +135.8% | 1.2% |
| Guinea | 11,592 | 13,783 | 18,388 | 24,697 | +113.1% | 7,746 | 9,195 | 12,355 | 16,817 | +117.1% | 1.0% |
| Somalia | 9,983 | 12,501 | 17,893 | 25,411 | +154.5% | 6,155 | 7,718 | 11,102 | 15,963 | +159.4% | 1.1% |
| Benin | 9,193 | 11,246 | 15,608 | 21,377 | +132.5% | 5,818 | 7,132 | 9,963 | 13,728 | +136.0% | 0.9% |
| South Sudan | 8,124 | 9,942 | 13,324 | 16,842 | +107.3% | 5,218 | 6,484 | 8,736 | 10,996 | +110.7% | 0.6% |
| Libya | 8,070 | 10,063 | 14,303 | 18,925 | +134.5% | 4,717 | 6,022 | 8,810 | 11,795 | +150.1% | 0.8% |
| Burundi | 7,992 | 9,936 | 14,466 | 20,532 | +156.9% | 4,993 | 6,278 | 9,304 | 13,321 | +166.8% | 0.9% |
| Togo | 7,031 | 8,496 | 11,490 | 15,157 | +115.6% | 4,351 | 5,305 | 7,264 | 9,673 | +122.3% | 0.6% |
| Sierra Leone | 6,357 | 7,667 | 10,455 | 13,982 | +119.9% | 4,071 | 4,929 | 6,790 | 9,212 | +126.3% | 0.6% |
| Liberia | 4,217 | 5,011 | 6,729 | 8,898 | +111.0% | 2,745 | 3,272 | 4,415 | 5,886 | +114.4% | 0.3% |
| Namibia | 4,205 | 5,188 | 7,189 | 9,624 | +128.9% | 2,520 | 3,137 | 4,428 | 6,039 | +139.6% | 0.4% |
| Mauritania | 3,605 | 4,381 | 6,099 | 8,477 | +135.1% | 2,281 | 2,775 | 3,886 | 5,456 | +139.2% | 0.3% |
| Congo | 3,575 | 4,460 | 6,195 | 8,255 | +130.9% | 2,264 | 2,846 | 3,991 | 5,330 | +135.4% | 0.3% |
| Réunion | 3,337 | 3,877 | 4,541 | 4,770 | +42.9% | 1,462 | 1,781 | 2,292 | 2,607 | +78.3% | 0.1% |
| Mauritius | 2,976 | 3,341 | 3,799 | 4,049 | +36.1% | 1,471 | 1,721 | 2,090 | 2,333 | +58.6% | 0.1% |
| Botswana | 2,900 | 3,550 | 4,921 | 6,643 | +129.1% | 1,558 | 1,914 | 2,692 | 3,718 | +138.6% | 0.2% |
| Eritrea | 2,689 | 3,174 | 4,234 | 5,681 | +111.3% | 1,703 | 2,015 | 2,687 | 3,648 | +114.2% | 0.2% |
| Central African Rep. | 2,635 | 3,123 | 4,217 | 6,147 | +133.3% | 1,698 | 1,992 | 2,652 | 3,900 | +129.7% | 0.2% |
| Lesotho | 2,136 | 2,435 | 3,128 | 4,084 | +91.2% | 1,341 | 1,524 | 2,004 | 2,667 | +98.9% | 0.1% |
| Gambia | 1,921 | 2,369 | 3,294 | 4,526 | +135.6% | 1,387 | 1,711 | 2,389 | 3,328 | +139.9% | 0.2% |
| Guinea-Bissau | 1,584 | 1,933 | 2,679 | 3,625 | +128.9% | 1,070 | 1,315 | 1,850 | 2,541 | +137.5% | 0.2% |
| Gabon | 1,573 | 1,895 | 2,562 | 3,316 | +110.8% | 994 | 1,212 | 1,673 | 2,179 | +119.2% | 0.1% |
| Eq. Guinea | 1,191 | 1,435 | 1,924 | 2,467 | +107.1% | 755 | 921 | 1,259 | 1,616 | +114.0% | 0.1% |
| Eswatini | 1,078 | 1,250 | 1,552 | 1,883 | +74.7% | 642 | 748 | 951 | 1,178 | +83.5% | 0.1% |
| Djibouti | 1,072 | 1,274 | 1,640 | 1,993 | +85.9% | 697 | 842 | 1,107 | 1,365 | +95.8% | 0.1% |
| Comoros | 576 | 665 | 859 | 1,092 | +89.6% | 349 | 406 | 533 | 687 | +96.8% | 0.0% |
| Cabo Verde | 448 | 546 | 732 | 975 | +117.6% | 318 | 388 | 527 | 708 | +122.6% | 0.0% |
| São Tomé & Príncipe | 84 | 101 | 138 | 177 | +110.7% | 54 | 65 | 90 | 115 | +113.0% | 0.0% |
| **Africa** | **1,215,256** | **1,469,458** | **1,991,889** | **2,643,954** | **+117.6%** | **726,250** | **884,599** | **1,215,361** | **1,635,503** | **+125.2%** | **100%** |

Change = percentage change 2024–2050. % of added deaths = share of the Africa-wide increase in annual deaths between 2024 and 2050.

**Table 5.** Cancer sites in Africa: 2024 burden and projections to 2050 (both sexes), ordered by number of new cases.

|  | **Incidence 2024** |  |  | **Mortality 2024** |  |  |  | **Projection to 2050** |  |  |  |
| **Cancer site** | **Cases** | **%** | **ASR** | **Deaths** | **%** | **ASR** | **MIR** | **Cases 2050** | **Change** | **Deaths 2050** | **Change** |
|---|---|---|---|---|---|---|---|---|---|---|---|
| Breast † | 225,435 | 19.0% | 41.36 | 99,987 | 13.9% | 18.92 | 0.44 | 460,102 | +104.1% | 211,289 | +111.3% |
| Cervix uteri † | 124,546 | 10.5% | 23.69 | 73,354 | 10.2% | 14.21 | 0.59 | 283,805 | +127.9% | 170,001 | +131.8% |
| Prostate † | 111,450 | 9.4% | 30.47 | 61,755 | 8.6% | 17.16 | 0.55 | 277,290 | +148.8% | 156,839 | +154.0% |
| Colorectum | 77,383 | 6.5% | 8.22 | 40,580 | 5.6% | 4.47 | 0.52 | 171,539 | +121.7% | 92,730 | +128.5% |
| Other specified cancers | 73,133 | 6.2% | 6.35 | 39,901 | 5.5% | 3.80 | 0.55 | 146,009 | +99.6% | 84,093 | +110.8% |
| Liver and intrahepatic bile ducts | 69,217 | 5.8% | 7.24 | 62,085 | 8.6% | 6.59 | 0.90 | 155,687 | +124.9% | 140,667 | +126.6% |
| Trachea, bronchus and lung | 46,937 | 4.0% | 5.35 | 40,985 | 5.7% | 4.70 | 0.87 | 102,324 | +118.0% | 89,831 | +119.2% |
| Non-Hodgkin lymphoma | 46,449 | 3.9% | 4.25 | 21,782 | 3.0% | 2.11 | 0.47 | 91,826 | +97.7% | 45,153 | +107.3% |
| Unspecified sites | 38,378 | 3.2% | 3.88 | 50,509 | 7.0% | 5.12 | 1.32 | 83,240 | +116.9% | 111,289 | +120.3% |
| Bladder | 33,420 | 2.8% | 3.80 | 18,597 | 2.6% | 2.18 | 0.56 | 79,561 | +138.1% | 45,361 | +143.9% |
| Stomach | 33,200 | 2.8% | 3.64 | 26,192 | 3.6% | 2.96 | 0.79 | 77,175 | +132.5% | 62,155 | +137.3% |
| Oesophagus | 32,666 | 2.8% | 3.58 | 29,285 | 4.1% | 3.27 | 0.90 | 82,000 | +151.0% | 74,336 | +153.8% |
| Leukaemia | 31,871 | 2.7% | 2.71 | 21,326 | 3.0% | 1.90 | 0.67 | 59,790 | +87.6% | 41,583 | +95.0% |
| Ovary † | 25,873 | 2.2% | 4.96 | 17,467 | 2.4% | 3.51 | 0.68 | 55,541 | +114.7% | 38,838 | +122.4% |
| Kaposi sarcoma | 22,521 | 1.9% | 1.79 | 8,950 | 1.2% | 0.72 | 0.40 | 48,373 | +114.8% | 19,415 | +116.9% |
| Pancreas | 20,844 | 1.8% | 2.36 | 19,909 | 2.8% | 2.28 | 0.96 | 47,814 | +129.4% | 45,968 | +130.9% |
| Thyroid | 20,797 | 1.8% | 1.97 | 3,429 | 0.5% | 0.35 | 0.16 | 39,435 | +89.6% | 7,380 | +115.2% |
| Brain, central nervous system | 20,172 | 1.7% | 1.75 | 17,782 | 2.5% | 1.59 | 0.88 | 37,012 | +83.5% | 33,315 | +87.4% |
| Corpus uteri † | 16,504 | 1.4% | 3.51 | 7,069 | 1.0% | 1.54 | 0.43 | 37,224 | +125.5% | 16,644 | +135.5% |
| Kidney | 15,751 | 1.3% | 1.36 | 6,575 | 0.9% | 0.66 | 0.42 | 29,350 | +86.3% | 13,893 | +111.3% |
| Lip, oral cavity | 15,357 | 1.3% | 1.62 | 9,156 | 1.3% | 1.01 | 0.60 | 35,019 | +128.0% | 21,731 | +137.3% |
| Nasopharynx | 12,363 | 1.0% | 1.12 | 6,648 | 0.9% | 0.65 | 0.54 | 24,507 | +98.2% | 13,979 | +110.3% |
| Larynx | 11,977 | 1.0% | 1.34 | 7,958 | 1.1% | 0.91 | 0.66 | 27,466 | +129.3% | 18,574 | +133.4% |
| Hodgkin lymphoma | 10,255 | 0.9% | 0.80 | 2,674 | 0.4% | 0.24 | 0.26 | 17,309 | +68.8% | 5,218 | +95.1% |
| Multiple myeloma | 9,672 | 0.8% | 1.08 | 7,033 | 1.0% | 0.80 | 0.73 | 21,771 | +125.1% | 16,178 | +130.0% |
| Melanoma of skin | 7,907 | 0.7% | 0.88 | 2,664 | 0.4% | 0.31 | 0.34 | 17,541 | +121.8% | 6,338 | +137.9% |
| Vulva † | 7,422 | 0.6% | 1.39 | 3,104 | 0.4% | 0.62 | 0.42 | 15,997 | +115.5% | 7,029 | +126.4% |
| Salivary glands | 5,449 | 0.5% | 0.54 | 2,832 | 0.4% | 0.30 | 0.52 | 11,987 | +120.0% | 6,587 | +132.6% |
| Gallbladder | 5,073 | 0.4% | 0.58 | 4,241 | 0.6% | 0.49 | 0.84 | 11,740 | +131.4% | 9,889 | +133.2% |
| Oropharynx | 3,127 | 0.3% | 0.32 | 1,899 | 0.3% | 0.20 | 0.61 | 7,055 | +125.6% | 4,433 | +133.4% |
| Testis † | 2,997 | 0.3% | 0.50 | 755 | 0.1% | 0.14 | 0.25 | 5,513 | +84.0% | 1,539 | +103.8% |
| Hypopharynx | 2,640 | 0.2% | 0.28 | 1,554 | 0.2% | 0.17 | 0.59 | 6,037 | +128.7% | 3,669 | +136.1% |
| Penis † | 2,596 | 0.2% | 0.56 | 970 | 0.1% | 0.22 | 0.37 | 6,246 | +140.6% | 2,473 | +154.9% |
| Vagina † | 2,342 | 0.2% | 0.46 | 1,202 | 0.2% | 0.24 | 0.51 | 5,118 | +118.5% | 2,780 | +131.3% |
| Mesothelioma | 889 | 0.1% | 0.10 | 814 | 0.1% | 0.09 | 0.92 | 1,950 | +119.3% | 1,793 | +120.3% |
| **Total (35 sites, excl. NMSC)** | **1,186,613** | **100%** |  | **721,023** | **100%** |  | **0.61** | **2,580,353** | **+117.5%** | **1,622,990** | **+125.1%** |

† Sex-specific cancer: the ASR is per 100,000 of the relevant sex (women for breast, cervix uteri, corpus uteri, ovary, vagina and vulva; men for prostate, penis and testis). Percentages use the 35-site total as denominator; non-melanoma skin cancer (28,643 cases; 5,227 deaths) is excluded. “Unspecified sites” has more deaths than cases (MIR > 1), a coding artefact. ASR, per 100,000 (world standard); Change = % change 2024–205

**Figure 4.**
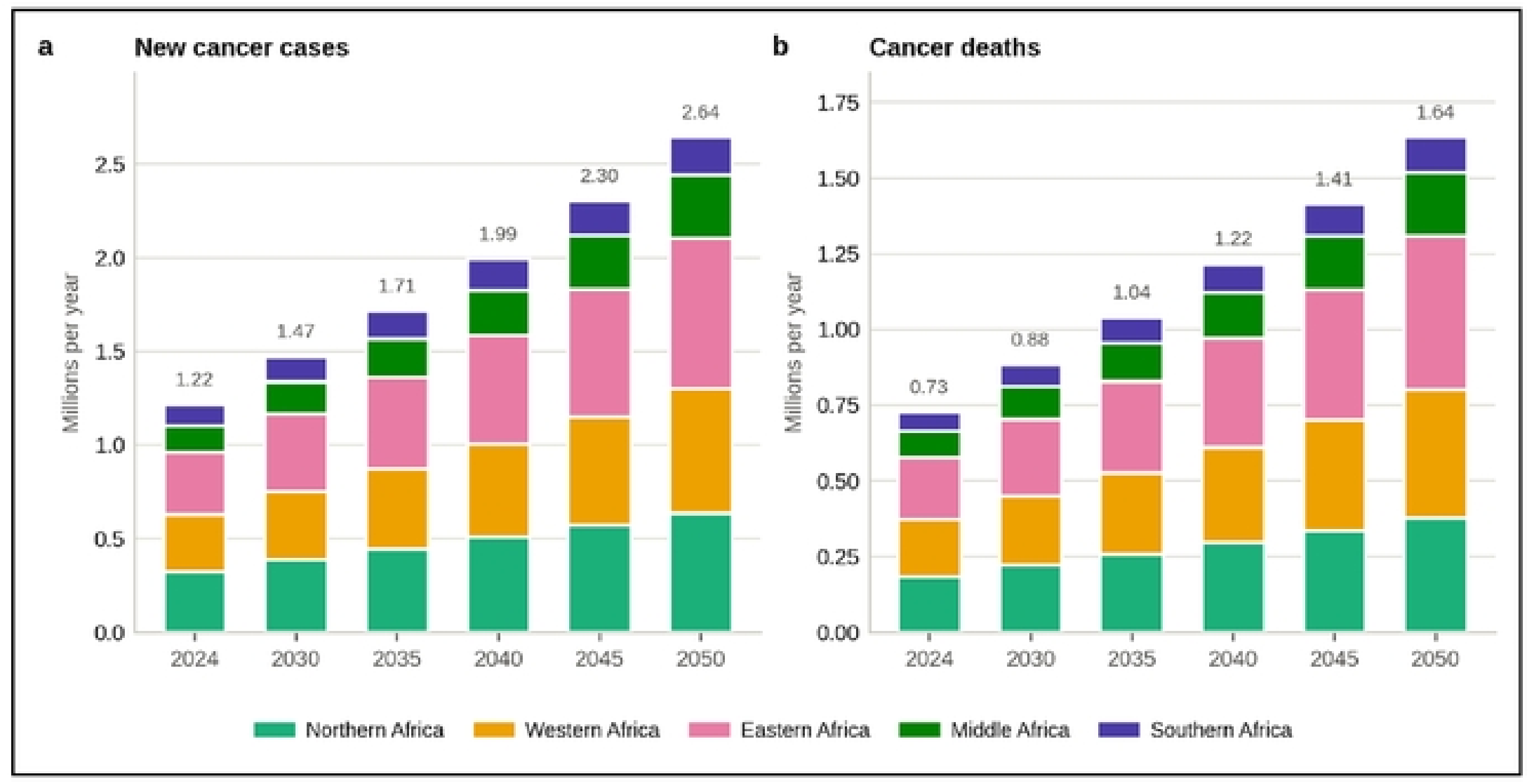
Projected annual new cancer cases (a) and cancer deaths (b) in Africa by UN sub-region, 2024-2050. Totals (millions) are shown above each bar. Projections hold 2024 age-specific rates constant.

**Figure 5.**
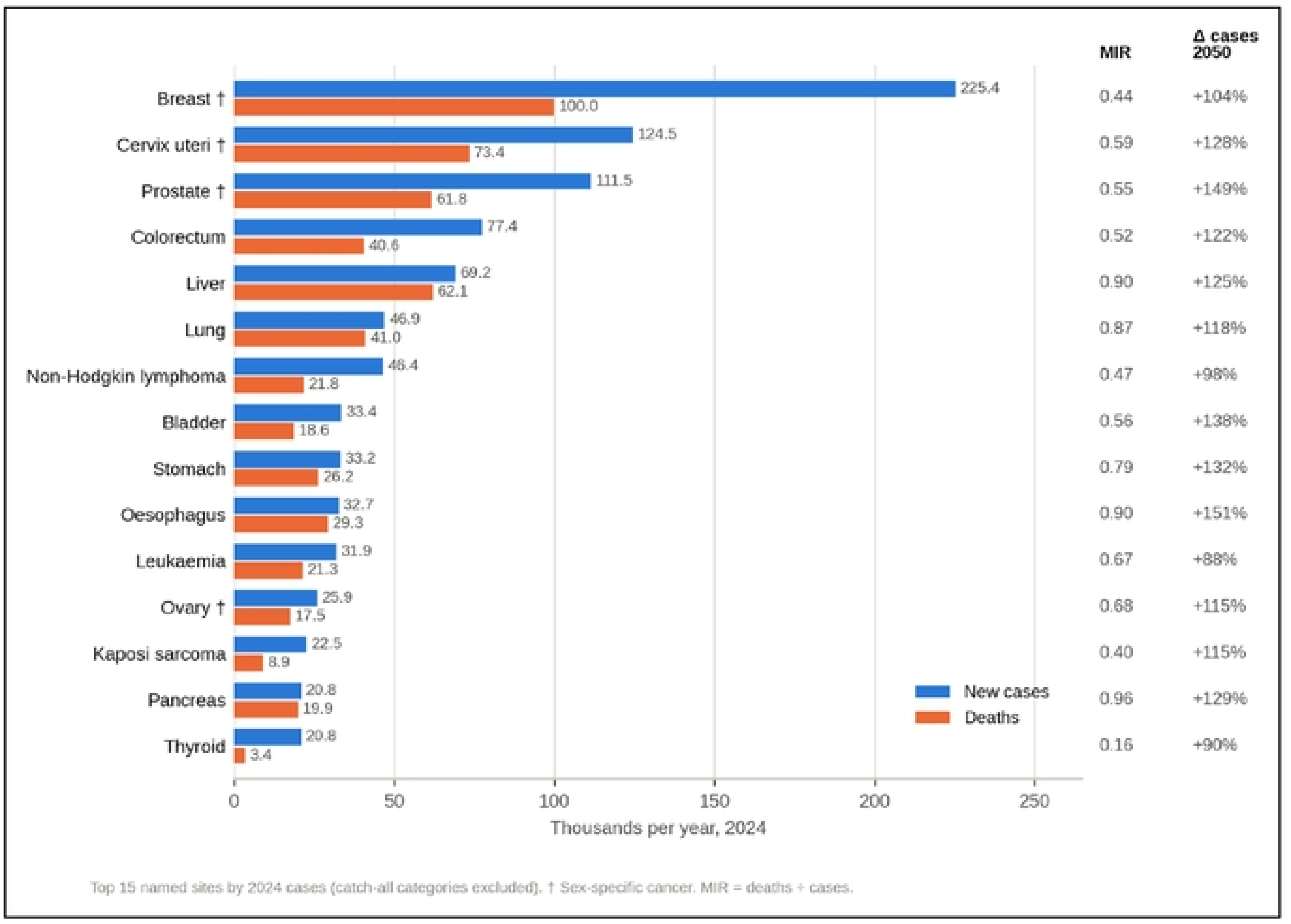
The 15 most common named cancers in Africa in 2024 by number of new cases (blue) and deaths (orange), thousands per year, with the mortality-to-incidence ratio (MIR) and projected percentage change in cases 2024-2050. Catch-all categories (other specified, unspecified sites) are excluded. † Sex-specific cancer. Both sexes are combined.

### Sex differences in mortality

Women accounted for most cancer deaths in 45 of 54 countries in 2024 (male:female ratio below 1; Figure 7; Table 6). Male predominance was concentrated in Northern Africa: Tunisia (1.48), Libya (1.35), Egypt (1.26), Morocco (1.12), Sudan (1.08) and Algeria (1.05), with the remaining male-predominant places being Réunion (1.49), Cabo Verde (1.06) and Chad (1.05). The ratio ranged from 0.51 in Eswatini to 1.49 in Réunion. The median ratio was 1.19 in Northern Africa compared with 0.75–0.83 in the other sub-regions (p = 0.003). Under constant 2024 rates, male deaths would grow faster than female deaths (+129.1% versus +121.8%), raising the continental ratio from 0.86 to 0.88 and the number of countries with male predominance from 9 to 12 (Benin, Botswana and South Africa would join the group). Because sex-specific incidence was not available, the contribution of sex-specific cancers (notably breast and cervical cancer in women and prostate cancer in men) to these ratios cannot be separated from that of other cancers.

**Table 6.** Cancer deaths by sex and country, 2024 and projected 2050 (all cancers), ordered by male:female ratio in 2024.

|  | **2024** |  |  | **2050 (projected)** |  |  | **Change 2024–2050** |  |
| **Country** | **Male** | **Female** | **M:F** | **Male** | **Female** | **M:F** | **Male** | **Female** |
|---|---|---|---|---|---|---|---|---|
| Réunion | 874 | 588 | 1.49 | 1,509 | 1,098 | 1.37 | +72.7% | +86.7% |
| Tunisia | 5,404 | 3,655 | 1.48 | 9,404 | 6,174 | 1.52 | +74.0% | +68.9% |
| Libya | 2,706 | 2,011 | 1.35 | 7,255 | 4,539 | 1.60 | +168.1% | +125.7% |
| Egypt | 44,821 | 35,691 | 1.26 | 94,103 | 70,814 | 1.33 | +110.0% | +98.4% |
| Morocco | 14,001 | 12,458 | 1.12 | 25,402 | 20,932 | 1.21 | +81.4% | +68.0% |
| Sudan | 13,351 | 12,415 | 1.08 | 31,135 | 30,732 | 1.01 | +133.2% | +147.5% |
| Cabo Verde | 164 | 154 | 1.06 | 425 | 283 | 1.50 | +159.1% | +83.8% |
| Algeria | 19,030 | 18,105 | 1.05 | 42,982 | 34,278 | 1.25 | +125.9% | +89.3% |
| Chad | 6,167 | 5,880 | 1.05 | 15,989 | 14,753 | 1.08 | +159.3% | +150.9% |
| Benin | 2,894 | 2,924 | 0.99 | 7,083 | 6,645 | 1.07 | +144.7% | +127.3% |
| Niger | 5,155 | 5,271 | 0.98 | 13,564 | 13,764 | 0.99 | +163.1% | +161.1% |
| Mauritius | 718 | 753 | 0.95 | 1,164 | 1,169 | 1.00 | +62.1% | +55.2% |
| Botswana | 759 | 799 | 0.95 | 1,909 | 1,809 | 1.06 | +151.5% | +126.4% |
| Angola | 7,882 | 8,308 | 0.95 | 19,062 | 19,467 | 0.98 | +141.8% | +134.3% |
| Comoros | 169 | 180 | 0.94 | 329 | 358 | 0.92 | +94.7% | +98.9% |
| South Africa | 26,474 | 28,882 | 0.92 | 51,651 | 50,550 | 1.02 | +95.1% | +75.0% |
| Eq. Guinea | 353 | 402 | 0.88 | 797 | 818 | 0.97 | +125.8% | +103.5% |
| Congo | 1,049 | 1,215 | 0.86 | 2,631 | 2,699 | 0.97 | +150.8% | +122.1% |
| Madagascar | 6,022 | 6,997 | 0.86 | 13,932 | 15,685 | 0.89 | +131.4% | +124.2% |
| Côte d'Ivoire | 5,846 | 6,864 | 0.85 | 13,942 | 16,918 | 0.82 | +138.5% | +146.5% |
| DR Congo | 20,052 | 24,209 | 0.83 | 46,978 | 57,510 | 0.82 | +134.3% | +137.6% |
| Tanzania | 8,431 | 10,230 | 0.82 | 22,885 | 26,056 | 0.88 | +171.4% | +154.7% |
| Djibouti | 310 | 387 | 0.80 | 635 | 731 | 0.87 | +104.8% | +88.9% |
| Namibia | 1,120 | 1,400 | 0.80 | 2,886 | 3,153 | 0.92 | +157.7% | +125.2% |
| Nigeria | 40,235 | 50,560 | 0.80 | 86,708 | 102,322 | 0.85 | +115.5% | +102.4% |
| Ghana | 7,786 | 9,876 | 0.79 | 18,083 | 21,178 | 0.85 | +132.3% | +114.4% |
| Senegal | 4,242 | 5,417 | 0.78 | 10,073 | 13,704 | 0.74 | +137.5% | +153.0% |
| Gabon | 436 | 558 | 0.78 | 967 | 1,212 | 0.80 | +121.8% | +117.2% |
| Sierra Leone | 1,785 | 2,286 | 0.78 | 4,168 | 5,044 | 0.83 | +133.5% | +120.6% |
| Mauritania | 999 | 1,282 | 0.78 | 2,336 | 3,120 | 0.75 | +133.8% | +143.4% |
| Burundi | 2,185 | 2,808 | 0.78 | 6,084 | 7,237 | 0.84 | +178.4% | +157.7% |
| Rwanda | 3,470 | 4,521 | 0.77 | 8,681 | 10,160 | 0.85 | +150.2% | +124.7% |
| Eritrea | 738 | 965 | 0.76 | 1,644 | 2,004 | 0.82 | +122.8% | +107.7% |
| Central African Rep. | 733 | 965 | 0.76 | 1,656 | 2,244 | 0.74 | +125.9% | +132.5% |
| Togo | 1,878 | 2,473 | 0.76 | 4,407 | 5,266 | 0.84 | +134.7% | +112.9% |
| Gambia | 588 | 799 | 0.74 | 1,479 | 1,849 | 0.80 | +151.5% | +131.4% |
| Cameroon | 4,103 | 5,616 | 0.73 | 10,861 | 14,213 | 0.76 | +164.7% | +153.1% |
| Zimbabwe | 6,910 | 9,468 | 0.73 | 13,981 | 20,433 | 0.68 | +102.3% | +115.8% |
| Guinea | 3,249 | 4,497 | 0.72 | 7,276 | 9,540 | 0.76 | +123.9% | +112.1% |
| Liberia | 1,140 | 1,605 | 0.71 | 2,480 | 3,406 | 0.73 | +117.5% | +112.2% |
| South Sudan | 2,151 | 3,067 | 0.70 | 4,731 | 6,265 | 0.76 | +119.9% | +104.3% |
| Uganda | 7,481 | 10,724 | 0.70 | 23,217 | 31,238 | 0.74 | +210.3% | +191.3% |
| Kenya | 9,327 | 13,561 | 0.69 | 23,171 | 32,548 | 0.71 | +148.4% | +140.0% |
| São Tomé & Príncipe | 22 | 32 | 0.69 | 45 | 70 | 0.64 | +104.5% | +118.8% |
| Burkina Faso | 3,547 | 5,447 | 0.65 | 9,381 | 13,023 | 0.72 | +164.5% | +139.1% |
| Mozambique | 5,757 | 8,888 | 0.65 | 14,794 | 20,635 | 0.72 | +157.0% | +132.2% |
| Mali | 3,530 | 5,496 | 0.64 | 8,859 | 13,927 | 0.64 | +151.0% | +153.4% |
| Somalia | 2,387 | 3,768 | 0.63 | 6,147 | 9,816 | 0.63 | +157.5% | +160.5% |
| Guinea-Bissau | 410 | 660 | 0.62 | 1,059 | 1,481 | 0.72 | +158.3% | +124.4% |
| Lesotho | 506 | 835 | 0.61 | 1,138 | 1,529 | 0.74 | +124.9% | +83.1% |
| Ethiopia | 16,994 | 29,847 | 0.57 | 41,505 | 71,842 | 0.58 | +144.2% | +140.7% |
| Zambia | 3,450 | 6,342 | 0.54 | 11,456 | 18,008 | 0.64 | +232.1% | +183.9% |
| Malawi | 4,734 | 8,942 | 0.53 | 12,516 | 23,520 | 0.53 | +164.4% | +163.0% |
| Eswatini | 218 | 424 | 0.51 | 441 | 736 | 0.60 | +102.3% | +73.6% |
| **Africa** | **334,743** | **391,507** | **0.86** | **766,996** | **868,505** | **0.88** | **+129.1%** | **+121.8%** |

M:F, male:female ratio of cancer deaths (ratio > 1: more male deaths). Sex-specific incidence was not available. Male and female counts may differ from the both-sexes total by rounding (at most 1 per country).

**Figure 6.**
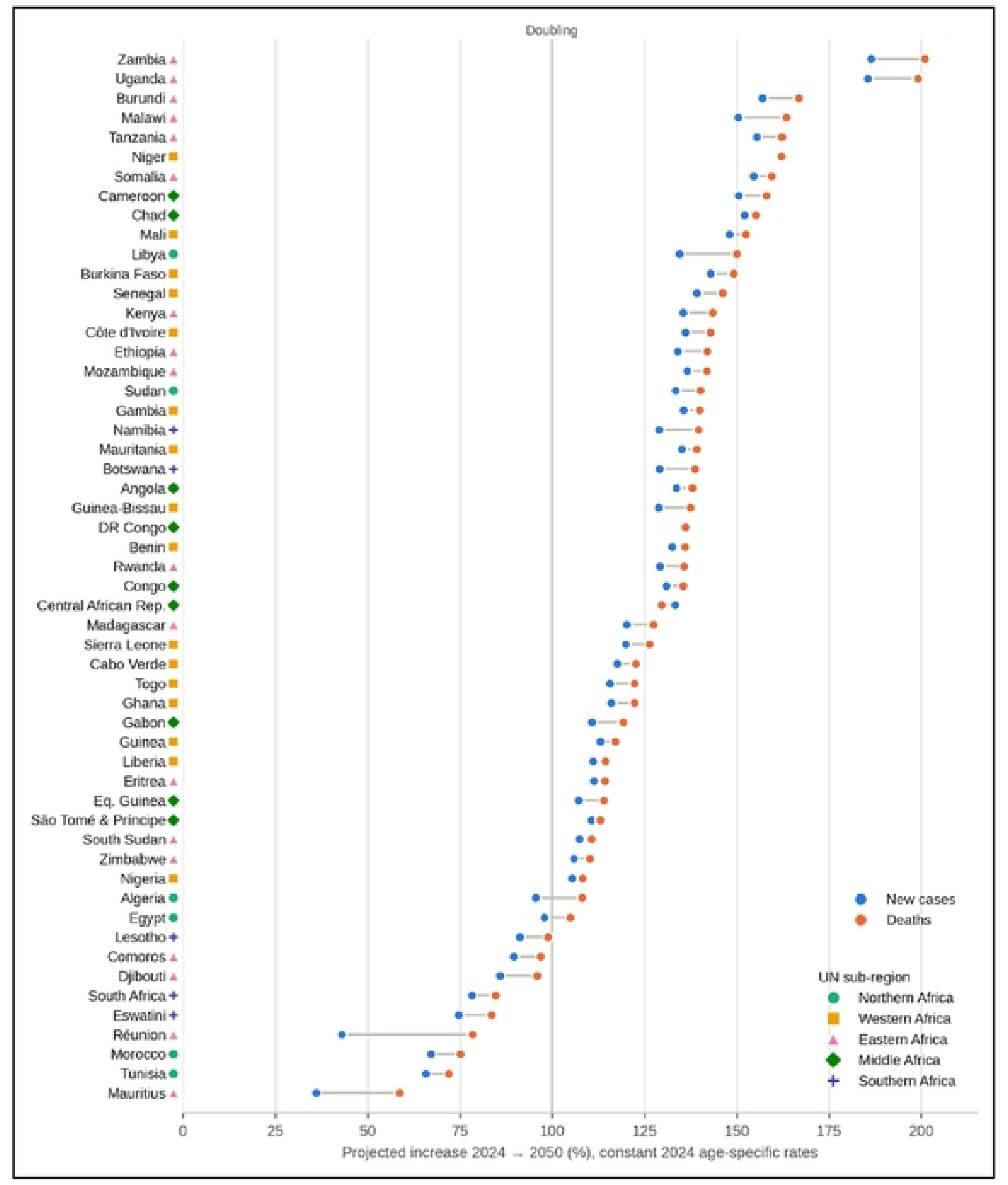
Projected percentage increase in new cases (blue) and deaths (orange) between 2024 and 2050 by country, ordered by the increase in deaths. Markers at the left identify the UN sub-region. The vertical line marks a doubling. Constant 2024 age-specific rates.

**Figure 7.**
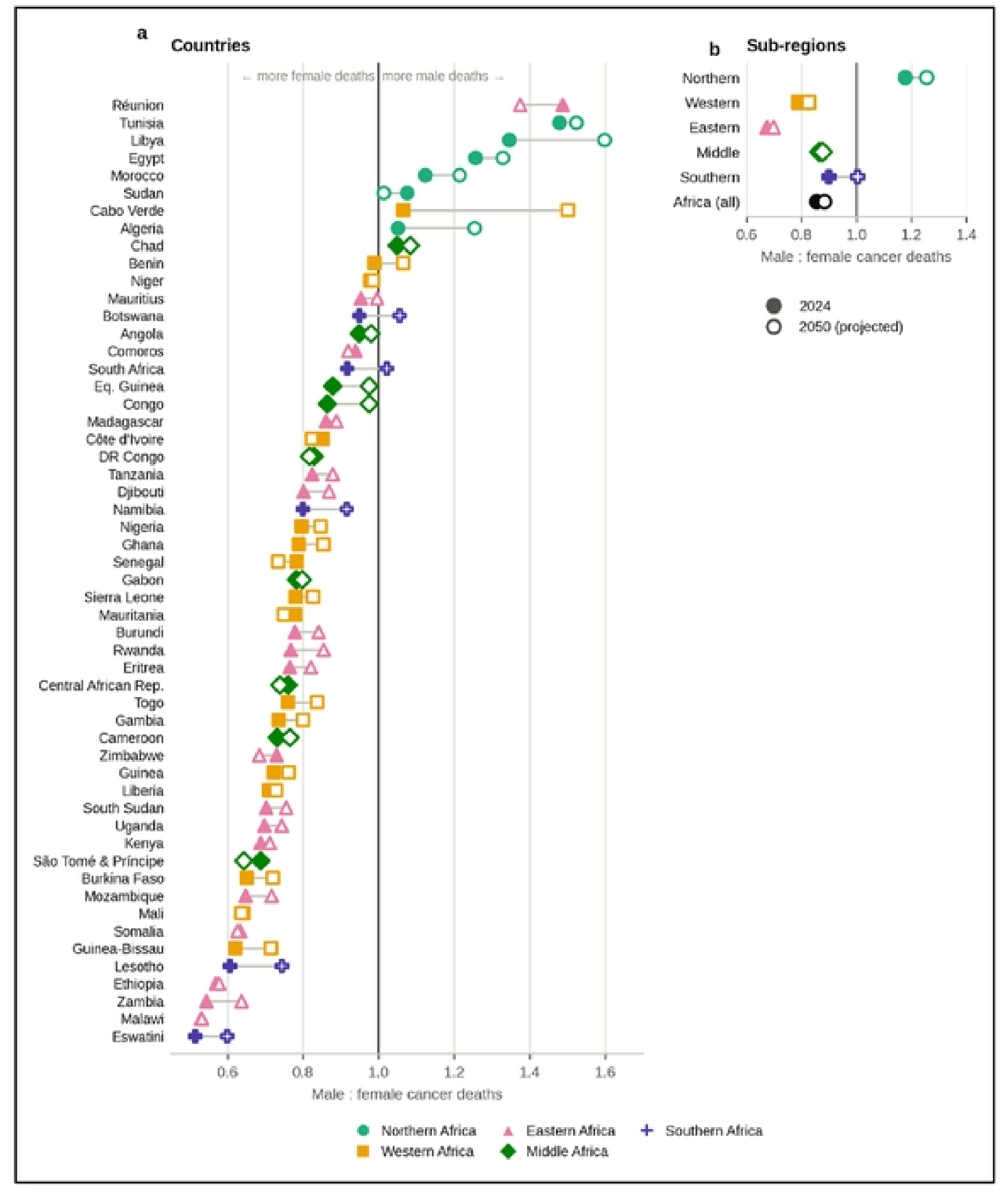
Male-to-female ratio of cancer deaths by country (a) and UN sub-region (b), 2024 (filled symbols) and projected 2050 (open symbols). Values above 1 indicate more male deaths. Symbol and color identify the UN sub-region. Sex-specific incidence was not available.

**Figure 8.**
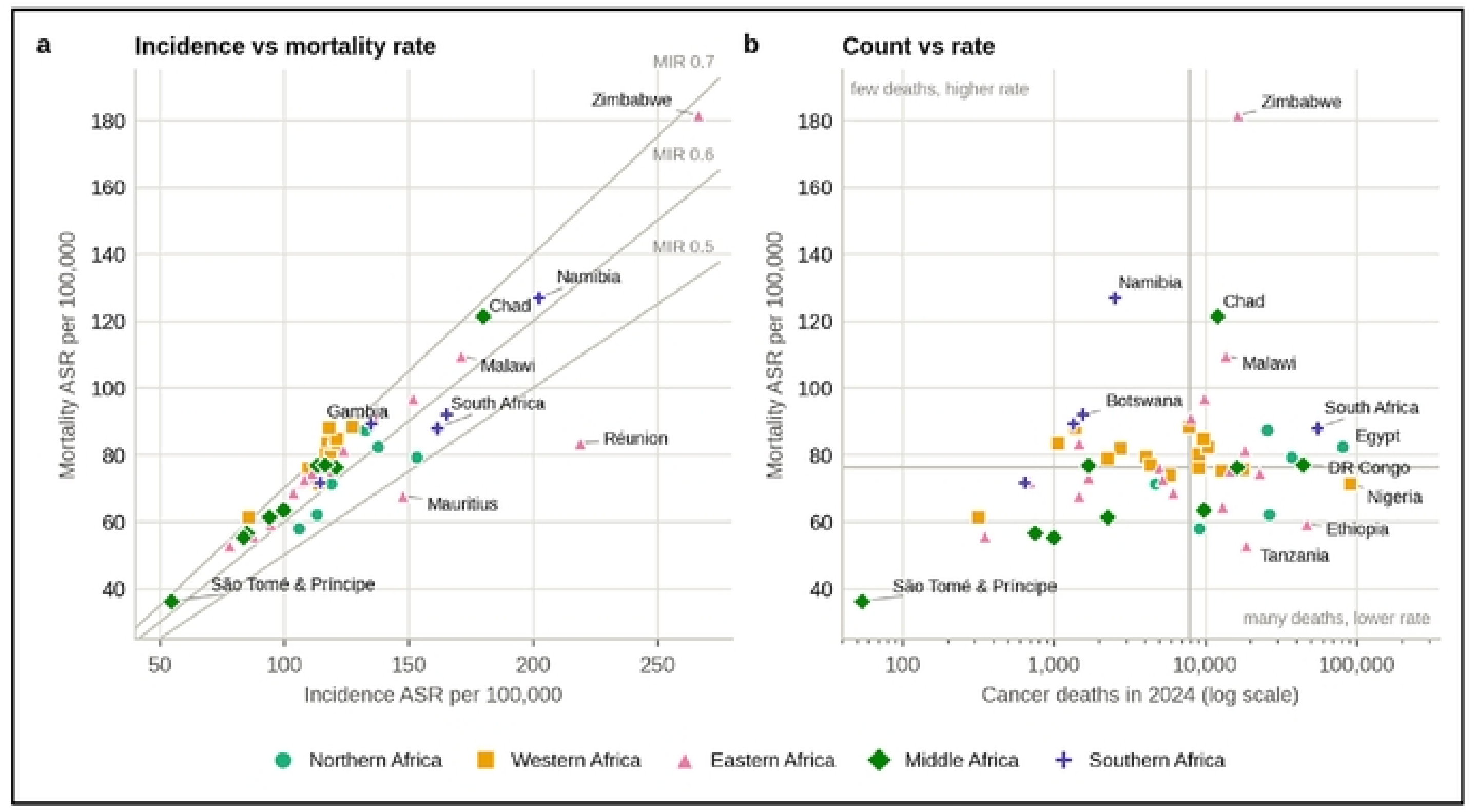
(a) Incidence versus mortality age-standardized rate by country, 2024; thin lines show constant mortality-to-incidence ratios of 0.5, 0.6 and 0.7. (b) Number of cancer deaths (log scale) versus mortality ASR; lines mark the median deaths and the median ASR. Symbol and color identify the UN sub-region.

### Projections to 2050

If 2024 age-specific rates remained constant, annual new cases would increase from 1.22 million to 1.47 million in 2030, 1.99 million in 2040 and 2.64 million in 2050 (+117.6%; 1,428,698 additional cases per year), and annual deaths from 0.73 million to 0.88, 1.22 and 1.64 million (+125.2%; 909,253 additional deaths per year) (Figure 1; Table 1). Cases and deaths would double around 2047 and 2046, respectively, at mean annual growth of 3.0% and 3.2%. Deaths would grow faster than cases in 53 of 54 countries (the exception being Central African Rep.), which is consistent with an ageing population shifting towards ages at which cancer mortality is concentrated.

Growth was fastest in Eastern (cases +139.7%; deaths +148.4%) and Middle Africa (+138.5%; +140.9%), intermediate in Western Africa (+119.0%; +123.6%) and slowest in Northern (+96.6%; +105.7%) and Southern Africa (+81.7%; +88.6%) (Table 2; Figure 4). Eastern Africa would account for 32.7% of the added cases and 33.3% of the added deaths, Western Africa 25.3% and 25.7%, and Northern Africa 21.9% and 21.3%; by 2050 Eastern Africa’s share of all cases would rise from 27.5% to 30.3%. Cases would more than double in 43 countries and deaths in 45 (Figure 6; Table 4). The largest relative increases in cases were projected for Zambia, Uganda, Niger, Burundi and Tanzania (+186%, +186%, +162%, +157%, +155%) and in deaths for Zambia, Uganda, Burundi, Malawi and Tanzania (+201%, +199%, +167%, +163%, +162%); the smallest were in Mauritius, Réunion, Tunisia and Morocco (+36%, +43%, +66%, +67% for cases). Relative growth was associated with population size (ρ = 0.38, p = 0.004) but not with the 2024 incidence ASR (ρ = 0.01).

The added burden would be concentrated: Nigeria alone would account for 10.8% of the added deaths and 11.2% of the added cases; the five countries with the largest increases would account for 39.2% of added deaths and the ten largest for 58.5% (Table 7; Supplementary Figure S4). By cancer site, the fastest projected growth in cases among sites with substantial numbers was for oesophagus (+151%), prostate (+149%), bladder (+138%) and stomach (+132%), and the slowest for Hodgkin lymphoma (+69%), brain and central nervous system tumours (+83%), leukaemia (+88%) and thyroid cancer (+90%) (Supplementary Figure S3). Cancers concentrated at older ages grow faster under a demographic-only scenario, whereas cancers with substantial burden at younger ages grow more slowly; breast cancer cases rise by +104% and cervical cancer by +128%.

**Table 7a.** Countries contributing most to the projected increase in cancer deaths and cases, 2024–2050.

| **Country** | **Sub-region** | **Added deaths** | **% of Africa total** | **Cumulative %** | **Added cases** | **% of Africa total** | **Deaths change** |
|---|---|---|---|---|---|---|---|
| Nigeria | Western | 98,236 | 10.8% | 10.8% | 160,483 | 11.2% | +108.2% |
| Egypt | Northern | 84,405 | 9.3% | 20.1% | 134,466 | 9.4% | +104.8% |
| Ethiopia | Eastern | 66,506 | 7.3% | 27.4% | 106,198 | 7.4% | +142.0% |
| DR Congo | Middle | 60,227 | 6.6% | 34.0% | 94,654 | 6.6% | +136.1% |
| South Africa | Southern | 46,844 | 5.2% | 39.2% | 79,509 | 5.6% | +84.6% |
| Algeria | Northern | 40,125 | 4.4% | 43.6% | 69,565 | 4.9% | +108.1% |
| Uganda | Eastern | 36,250 | 4.0% | 47.6% | 55,590 | 3.9% | +199.1% |
| Sudan | Northern | 36,101 | 4.0% | 51.5% | 54,683 | 3.8% | +140.1% |
| Kenya | Eastern | 32,830 | 3.6% | 55.2% | 48,571 | 3.4% | +143.4% |
| Tanzania | Eastern | 30,280 | 3.3% | 58.5% | 45,151 | 3.2% | +162.3% |

Ranked by added annual deaths between 2024 and 2050. Cumulative % refers to deaths.

**Table 7b.** Countries whose rank by absolute number of deaths differ most from their rank by age-standardized mortality rate, 2024.

| **Country** | **Deaths 2024** | **Rank by deaths** | **Mortality ASR** | **Rank by ASR** | **Rank difference** |
|---|---|---|---|---|---|
| Ethiopia | 46,841 | 4 | 59.4 | 48 | -44 |
| Tanzania | 18,661 | 10 | 52.8 | 53 | -43 |
| Nigeria | 90,795 | 1 | 71.3 | 40 | -39 |
| Morocco | 26,459 | 7 | 62.2 | 45 | -38 |
| Madagascar | 13,019 | 17 | 64.4 | 43 | -26 |
| Tunisia | 9,059 | 24 | 58.0 | 49 | -25 |
| Réunion | 1,462 | 44 | 83.6 | 14 | +30 |
| Guinea-Bissau | 1,070 | 47 | 83.5 | 15 | +32 |
| Namibia | 2,520 | 37 | 126.9 | 2 | +35 |
| The Gambia | 1,387 | 45 | 88.0 | 10 | +35 |
| Botswana | 1,558 | 42 | 92.0 | 6 | +36 |
| Lesotho | 1,341 | 46 | 89.2 | 8 | +38 |

Rank 1 = highest among 54. Rank difference = rank by deaths minus rank by ASR; negative values indicate a large absolute burden with relatively low age-standardized mortality, positive values a small absolute burden with relatively high age-standardized mortality

## Discussion

Using the latest GLOBOCAN estimates, we found that Africa recorded about 1,215,256 new cancer cases and 726,250 cancer deaths in 2024, that the burden was concentrated in a few large countries whereas the highest age-standardized rates were found elsewhere, that breast, cervical, prostate, colorectal and liver cancers dominated, and that, if 2024 age-specific rates were to stay constant, population growth and ageing alone would more than double annual cases and deaths by 2050. The fastest growth would occur in Eastern and Middle Africa, and a small number of countries would account for most of the added burden.

Africa accounted for an estimated 5.9% of the 20.6 million new cancer cases but 7.4% of the 9.8 million cancer deaths worldwide in 2024 [2], although it is home to about 18% of the world’s population [5]. The relatively small share of cases probably reflects the young age structure of African populations, in which cancer is still less common, and possibly incomplete case detection and registration. The larger share of deaths is consistent with a higher case fatality: the continental MIR of 0.60 compares with about 0.48 globally (9.8 million deaths for 20.6 million cases, using the GLOBOCAN 2024 headline figures) and is consistent with later stage at diagnosis, limited access to treatment and a different cancer mix [8, 15, 17]. The projected increase is also steeper than the global average. Under constant 2024 age-specific rates, we estimated that the number of new cases in Africa would increase by +118% between 2024 and 2050, compared with a global projected increase of 67% [2], and that by 2050 Africa would account for about 7.7% of global cases. The direction agrees with independent forecasts, which suggest that the growth in cancer deaths will be concentrated in low- and middle-income countries [4]. The global figures are the GLOBOCAN 2024 headline results and are used here only for context.

Our estimates are of the same order of magnitude as earlier ones, but direct comparison across GLOBOCAN releases is not appropriate because of changes in data sources, methods, population denominators and country coverage. GLOBOCAN 2020 estimated about 1.1 million new cases and 711,429 deaths in Africa [17], and 801,392 new cases and 520,158 deaths in sub-Saharan Africa [14]. When we approximated sub-Saharan Africa by Africa excluding UN Northern Africa, we obtained 891,673 cases and 542,602 deaths for 2024, that is 11% and 4% higher than the 2020 figures, an increase compatible with four years of population growth and ageing. Our projected numbers for 2040 (1,484,718 cases and 918,448 deaths) are also close to the “nearly double”, approximately 1.5 million cases and 1 million deaths, projected for that year in earlier work [14], which suggests that the demographic scenario is robust to changes in release. The continental MIR (0.60) was lower than that reported for GLOBOCAN 2020 (0.64) [17]; we do not interpret this as an improvement in outcomes, because it may equally reflect changes in estimation methods.

Absolute numbers were dominated by populous countries: Nigeria, Egypt, South Africa, Ethiopia and Algeria accounted for 44.7% of cases, whereas the countries with the highest age-standardized rates were often small (for example Namibia, Botswana and Lesotho) or lay in Southern or Eastern Africa. Both perspectives matter: absolute numbers determine the demand for services, whereas age-standardized rates describe the risk to individuals and are the appropriate basis for comparing populations. Southern Africa had the highest approximate ASRs (incidence 161.7; mortality 89.4 per 100,000). Possible explanations include a high burden of HIV-associated malignancies and of cervical cancer [6, 7], which is particularly frequent in southern and eastern Africa [26, 27], together with the earlier onset of the cancer transition that accompanies higher human development [3]. The estimates for Zimbabwe (incidence ASR 266.3) are the most extreme in the dataset. High mortality rates for Zimbabwe were also noted for GLOBOCAN 2020 [17]. Because national estimates for several countries rest on a few registries [14], such values need validation against primary sources before they are used for comparisons or resource allocation.

Northern Africa combined comparatively high incidence with the lowest MIR (with Southern Africa), and it was the only sub-region with a male predominance of cancer deaths. Higher human development and stronger health systems are associated with lower MIR [17], and the very low MIR in Réunion (0.44) and Mauritius (0.49) is consistent with this. National registry data from Egypt show a large contribution of liver and bladder cancers [28], for which hepatitis C and schistosomiasis have historically been important risk factors, and tobacco use, more common among men, is a leading cause of cancer worldwide [4, 29]; these factors could raise male mortality, but we could not test them with the data available. Eastern Africa had the lowest approximate ASRs but the largest number of people and the fastest projected growth, so that it would carry one third of the added burden. Western and Middle Africa had the highest median MIR (0.65 and 0.63), with particularly high values in The Gambia, Cabo Verde, Guinea-Bissau, Senegal and Guinea; this could reflect late diagnosis and limited treatment [12, 15], but could also be an artefact of incomplete incidence registration, which inflates the MIR [25]. The MIR was not significantly related to incidence ASR across countries, and it should be interpreted as a crude indicator that prompts a closer look at survival data, rather than as a measure of quality of care.

Breast cancer was both the most frequently diagnosed cancer (225,435 cases; 19.0% of the 35-site total) and the leading cause of cancer death (99,987), followed by cervical cancer (124,546 cases; 73,354 deaths). In Africa, breast cancer is frequently diagnosed at an advanced stage, and survival depends strongly on stage and on the level of human development [8, 9]. The site-specific MIR for breast cancer (0.44) was much lower than for liver (0.90), oesophageal (0.90) or lung cancer (0.87), which underlines that a substantial fraction of breast cancer deaths could be averted through earlier diagnosis and access to treatment, as envisaged by the WHO Global Breast Cancer Initiative [30]. Cervical cancer, a largely preventable cancer, remains the second most common cancer and the second leading cause of cancer death. The highest rates worldwide are found in sub-Saharan Africa [26, 27], incidence has not declined in many registries in the region [31], coverage of cervical screening is low in most low- and middle-income countries [32], and the introduction of HPV vaccination has been uneven [33]. HIV substantially increases the risk of cervical cancer [7].

Prostate cancer was the third most common cancer, with projected growth in cases of +149% by 2050, the fastest among the five most common cancers; registry data suggest a real rise in incidence in sub-Saharan Africa, in addition to ageing and increased detection [34]. Liver cancer caused 62,085 deaths from 69,217 cases (MIR 0.90); patients typically present late and survive for a short time [35], so prevention through hepatitis B vaccination and reduction of other risk factors is the main lever. Lung cancer (40,985 deaths) is smaller in absolute terms but may grow as tobacco use and urbanization increase [3]. The high MIR of “unspecified sites” and the more than 38,000 cases and 50,000 deaths registered as unspecified illustrate the diagnostic gaps that persist. Childhood cancers, which are important in sub-Saharan Africa [36], could not be examined because the data were not available by age group.

Women accounted for 53.9% of cancer deaths in Africa in 2024, and in 45 of 54 countries female deaths exceeded male deaths. This pattern contrasts with the global situation, where the lifetime risk of dying from cancer is higher in men than in women [2], and reflects the burden of breast and cervical cancer in African women, which are, respectively, the first and second most frequent causes of cancer death in the continent. Male predominance was concentrated in Northern Africa (median male:female ratio 1.19), plus Réunion, Cabo Verde and Chad. Because of faster growth in male than in female deaths under the demographic scenario (+129% versus +122%), the ratio would move from 0.86 to 0.88, a modest change that could be much larger if male-dominated risk factors, in particular tobacco, become more common. Interpretation is limited by the absence of sex-specific incidence.

The projected doubling of cancer cases and deaths by about 2047 under constant age-specific rates is due entirely to population growth and ageing. Deaths grew faster than cases in 53 of 54 countries, consistent with an ageing population that increasingly reaches the ages at which cancer mortality is concentrated. Growth was greatest in Eastern and Middle Africa, where populations are growing fastest, and lowest in Northern and Southern Africa, which are further ahead in the demographic transition. The relative increase was associated with population size but not with current incidence, so that the highest relative increases (for example Zambia, Uganda, Burundi, Malawi and Tanzania) are not in countries with the highest rates today. The added burden would be highly concentrated, with Nigeria, Egypt, Ethiopia, DR Congo and South Africa contributing 39.2% of the additional deaths. Because the scenario keeps age-specific rates constant, it should be regarded as a floor rather than a forecast: continuing changes in lifestyle and infection patterns associated with development could push rates up [3], while prevention, early detection and improved treatment could reduce them, as targeted by the WHO elimination and breast cancer initiatives [30, 37]. The population projections themselves are uncertain, particularly for fertility in Africa [5, 38], which affects the absolute numbers but not the direction of change.

### Strengths and limitations

Strengths of this analysis are the use of the most recent GLOBOCAN release, the systematic coverage of all 54 African countries and territories with a common methodology, the combination of counts, rates, cumulative risk, projections, site and sex, and the checks carried out on the internal consistency of the files. Several limitations should be noted. First, the estimates are modelled; for most African countries they are extrapolated from limited registry data, and for small populations, or unusually high or low values (for example São Tomé and Príncipe, Cabo Verde, Comoros, Réunion and Zimbabwe), the uncertainty is substantial. The data provide no uncertainty intervals, so differences between neighboring countries should not be over-interpreted. Second, the projections assume constant age-specific rates and therefore exclude the effects of changing risk factors, screening, vaccination and treatment. Third, no Africa-wide or sub-regional ASRs were available; our approximations by population weighting were internally consistent with a site-level cross-check but are not official estimates, and the population denominators were back-calculated from rounded crude rates. Fourth, sex-specific data were available for mortality only, and age-specific data could not be analyzed; childhood and adolescent cancers were therefore not examined. Fifth, the MIR is a crude proxy for survival, and all associations are ecological and exploratory.

Finally, the dataset covers Africa only, so comparisons with other regions rely on published global headline figures.

### Implications for policy, practice and research

Planning should use both absolute and rate-based indicators. The five countries with most cases and the countries with highest age-standardized rates are largely different. Large countries (Nigeria, Egypt, Ethiopia, DR Congo, South Africa, Algeria) require expansion of service capacity at scale, whereas countries such as Namibia, Botswana, Chad, Malawi and Zambia have high risk in relatively small populations, where targeted interventions could have a large effect on rates.

Prevention and early detection offer the largest gains. The leading cancers include several with proven prevention or early-detection routes: cervical cancer (HPV vaccination and screen-and-treat, in line with the WHO 90–70–90 targets for 2030 [37]), liver cancer (hepatitis B vaccination and control of other risk factors), tobacco-related cancers, and breast cancer (earlier diagnosis and timely treatment, as in the Global Breast Cancer Initiative [30]). Integration of cervical screening and treatment into HIV services is particularly relevant for Southern and Eastern Africa [7].

Health systems need to prepare for a doubling of demand. Even the demographic scenario implies about 909,253 additional deaths and 1,428,698 additional cases per year by 2050. This requires investment in pathology and imaging, oncology workforce, radiotherapy [10], essential cancer medicines, and palliative care and access to pain relief [11], within national cancer control plans and universal health coverage [15]. Reduction of diagnostic delay, for example through community awareness and health-literacy interventions and shorter referral pathways, is an important complement [12].

Cancer registration must be expanded. Estimates for many countries rest on very limited data. Investment in population-based registries, and in linked mortality and survival data, is essential to monitor trends, to validate modelled estimates and to evaluate interventions [13, 14].

*Research priorities.* Future analyses should incorporate sex- and age-specific incidence and survival, uncertainty around estimates, scenarios with changing risk (for example rising tobacco use or successful vaccination and screening program), and links to indicators of development, health-system capacity and access to treatment. Country-level validation of the extreme values identified here, including Zimbabwe, and studies of cancer awareness and health literacy among the general population and in vulnerable groups, are also needed.

## Conclusion

Cancer already causes about 726,250 deaths a year in Africa, and on demographic trends alone the numbers of new cases and deaths would more than double by 2050, at a rate well above the global average. The burden is concentrated in a small number of populous countries, whereas the highest age-standardized risks are found in other countries, particularly in Southern and Eastern Africa.

Cancers with effective prevention or early-detection options — cervical, breast, liver and tobacco-related cancers — account for a large share of cases and deaths. Strengthening registration, prevention and early diagnosis, and expanding treatment and palliative care capacity in step with population growth, are essential to avoid the projected increase being realized in full.

## Ethics approval and consent to participate

Not applicable. The study used publicly available, aggregated data from the Global Cancer Observatory and involved no individual-level data.

## Data availability

All data analyzed in this study are publicly available. Cancer mortality and morbidity estimates for 2024 and projections to 2050 were obtained from the International Agency for Research on Cancer (IARC) Global Cancer Observatory, GLOBOCAN 2024 (Cancer Today and Cancer Tomorrow; https://gco.iarc.who.int; accessed September 2026).

## Competing interests

The authors declare no competing interests.

## Funding

This research received no specific grant from any funding agency in the public, commercial, or not-for-profit sectors.

## Author contributions

Conceptualization: Mohammed Elmadani, Orsolya Máté

Methodology: Mohammed Elmadani, Bashir Ibrahim

Data curation: Mohammed Elmadani, Saif-alnasr H. Mohammed

Formal analysis: Mohammed Elmadani, Ahmed A. A. Omer

Visualization: Mohammed Elmadani

Investigation (literature review and interpretation): Abdelrhman Ahmed Galaleldin Altijani, Hamza Abdullah Mohammed Adam, Bhgah Ibrahim Yusuf Adam, Ahmed Abdelgadir Mohamed Elzaki

Writing – original draft: Mohammed Elmadani

Writing – review & editing: All authors Supervision: Orsolya Máté, Klara Simon

Project administration: Mohammed Elmadani

All authors read and approved of the final manuscript and agree to be accountable for all aspects of the work.

## Use of artificial intelligence

During the preparation of the original submission, the authors used Claude (Anthropic) to help with data processing, language editing and drafting of revised text, and auditing. The authors checked all AI-assisted outputs against the primary data sources and took full responsibility for the content of the manuscript. No AI tool is listed as an author.

## Acknowledgements

None

## Notes

### Competing Interest Statement

The authors have declared no competing interest.

### Clinical Trial

NA

